# Trajectories of unpaid caregiving intensity and health behaviours across the lifecourse in the UK

**DOI:** 10.64898/2026.12.15.26370526

**Authors:** Enrico Pfeifer, Rebecca E Lacey, Baowen Xue, Hynek Pikhart, Anne McMunn

## Abstract

Unpaid caregiving is a dynamic role across the adult lifecourse, as people enter, leave and change their intensity of care. Changes in caregiving intensity might influence the capability, opportunity and motivation to enact health behaviours. However, how trajectories of caregiving intensity relate to health behaviours remains largely unexplored. This study included 8,556 adults who provided care in at least two consecutive waves of the UK Household Longitudinal Study. Latent class analysis identified trajectories based on weekly hours and place of care (inside or outside the household). Survey-weighted regression examined whether trajectories predicted subsequent physical inactivity, fruit and vegetable consumption, problematic drinking and smoking, adjusted for baseline behaviour and selected confounders. Five classes were identified, four stable (Low outside, 50.8%; Mixed outside, 11.4%; Low to medium inside, 17.8%; High inside, 15.1%) and one of increasing intensity (Increase, 5.0%). Compared to Low outside, High inside had higher odds of physical inactivity (OR=1.48, 95% CI: 1.24/1.77) and smoking (OR=1.58, 95% CI: 1.14/2.19), lower odds of problematic drinking (OR=0.75, 95% CI: 0.61/0.93) and lower fruit and vegetable consumption (β=−0.3, 95% CI: −0.4/−0.1), with similar estimates for Low to medium inside despite fewer hours of care. Associations did not differ by sex or lifecourse stage. Caring inside the household was generally linked to less favourable health behaviours, which might increase carers’ risk of poorer later-life health. Hours of care might therefore be an insufficient measure of caregiving intensity, and support systems based on hours might miss caregivers who provide intensive care but report fewer hours.

## 1. Introduction

Population ageing and the growing number of people living with long-term conditions have increased the demand for care, and much of this care is provided unpaid by family members, friends or neighbours. In the UK, around 5.8 million people provided unpaid care in 2021 (Office for National Statistics (ONS), 2023; Petrillo et al., 2024), and the economic value of this care has been estimated at £162 billion per year in England and Wales (Petrillo and Bennett, 2023). Besides, caregiving is a highly dynamic role, as around 7% of UK adults enter and around 6% exit caregiving in any given year (Petrillo and Bennett, 2022).

Unpaid caregiving is now recognised as a social determinant of health (McMunn, 2023). The evidence on caregiving intensity and mental health is relatively consistent. Prospective longitudinal studies have found declines in well-being and mental health following the transition into caregiving, particularly among those who provided more intensive care (Krämer and Bleidorn, 2024; Lacey et al., 2023). In the UK, psychological distress increased among those who provided 20 or more hours of care per week or who cared for someone inside their household (Lacey et al., 2023). In contrast, the evidence on physical health is less clear. Early research linked caregiving to poorer physical health and increased mortality (Pinquart and Sörensen, 2003; Vitaliano et al., 2003), whereas later population-based studies found lower mortality among caregivers compared to non-caregivers (Mehri et al., 2021; Roth et al., 2015) and no change in physical health functioning after the transition into caregiving (Lacey et al., 2023). Health behaviours such as physical activity, diet, smoking and alcohol consumption might represent an intermediate factor between caregiving and health in later life. As these behaviours are potentially modifiable, they might also be a target to improve the long-term health of caregivers (Fisher et al., 2011; Khaw et al., 2008).

This study draws on two theoretical perspectives, caregiving role theory and lifecourse theory. Caregiving role theory conceptualises caregiving as a ‘career’ that unfolds in five phases, namely the onset of caregiving, the recognition of the caregiving role, a shift in which caregiving becomes the dominant aspect of the relationship, a sustained period of caregiving and, lastly, the end of caregiving due to recovery, a move to institutional care or the death of the care recipient (Bruhn and Rebach, 2014; Montgomery et al., 2007; Pavalko and Woodbury, 2000). The theory therefore implies that (1) caregivers might start with a lower intensity and then increase it; (2) caregivers might provide care at a stable intensity over a longer period; and (3) decreases in intensity are likely to be uncommon, as care needs tend to remain stable or increase over the caregiving career and recovery of the care recipient is not considered a common end of caregiving. However, it must be acknowledged that the theory has been criticised for being too simplistic to capture the realities of caregiving in different contexts (Savundranayagam and Terrana, 2019; Theed et al., 2017). Besides, while related concepts such as role acceptance (Feliciano et al., 2022) and role captivity (Parkman, 2020) have been examined, the phases of caregiving role theory have rarely been tested against observed trajectories of caregiving intensity.

The second perspective, lifecourse theory, emphasises that the timing and context of transitions shape their consequences (Bartley, 2017; Dannefer, 2003). Transitions into, within and out of caregiving might therefore disrupt established routines differently, depending on the demands of the caregiving role and the resources available to the caregiver (Pavalko and Woodbury, 2000). Together, these perspectives suggest that caregiving might influence health behaviours through the components of the so-called COM-B model, which proposes that behaviour depends on the Capability, Opportunity and Motivation of a person (Michie et al., 2011).

Based on the perspective of role strain, high caregiving demands might prompt coping such as smoking or drinking and reduce the capability and opportunity to be physically active or to eat healthily(Fredman et al., 2010; Lyons et al., 2015; Pearlin et al., 1990). In contrast, the perspective of role enhancement suggests that lower-intensity caregiving, which allows a balance with other roles, might provide purpose, social connection and opportunities for health-promoting activities (Li et al., 2022; Pertl et al., 2019).

Caregiving intensity can be conceptualised as a multidimensional construct that encompasses the time, effort and emotional investment that caregivers dedicate to the role. Studies often consider the hours of care as an indicator of caregiving intensity (Lacey et al., 2023; Pinquart and Sörensen, 2003; Roth et al., 2009). Other studies consider the tasks performed by caregivers (Castellanos et al., 2019; Fredman et al., 2009; Li et al., 2022; Lyons et al., 2015) or the quality of the relationship between caregiver and care recipient (Li and Loke, 2013; Pinquart and Sörensen, 2007). However, large household panel studies rarely collect information on care tasks, which raises the question of whether the place of care might serve as a proxy for caregiving intensity (Norman and Purdam, 2013). Research suggests that caregivers who provide care inside the household experience a greater caregiving intensity than caregivers outside the household (Zhang and Bennett, 2024), whether measured in hours of care or in the type and frequency of care tasks (Koker, 2008). This might be because caregivers inside the household are more likely to provide personal care, such as helping with washing, dressing or eating, whereas care provided outside the household more often consists of practical help, company and coordination of care(Elmore et al., 2026; Skinner and Sogstad, 2022). Besides, caregiving outside the household offers more flexibility to step away when needed (Reynolds and James, 2021), while caregivers inside the household often face continuous demands (Caputo et al., 2016) and a greater emotional involvement (Carrino et al., 2022; Methi, 2024). The combination of hours and place of care is, therefore, considered to provide a meaningful approximation of caregiving intensity, as hours reflect the time demands of caregiving, while the place of care reflects the setting in which these demands are experienced.

Research on caregiving has increasingly moved from single transitions to longer caregiving trajectories. Two studies have used the Office for National Statistics Longitudinal Study, which links census records for England and Wales, to compare caregiving in 2001 and 2011. Robards et al. (2015) examined the stability of and transitions in caregiving between the two censuses, while Vlachantoni et al. (2016) found that movements between light and heavy caregiving occurred in both directions, with increases being more common than decreases. However, with only two observations ten years apart, these studies could not capture changes in caregiving that occurred within this ten-year gap. Retrospective life-history studies have addressed this limitation. Verbakel and Glijn (2025) identified trajectories of increasing, stable and decreasing care demands, intensity and complexity among Dutch caregivers, and Chin and Lin (2026) identified lifespan caregiving profiles that differed in onset, duration, recurrence and overlap. However, retrospective reports might be affected by recall bias in the timing and amount of care. Besides, prospective studies of caregiving trajectories have mostly relied on few time points (Lacey et al., 2023), and where annual panel data have been used over longer periods, the focus has been on whether a person provides care rather than on how intensively (( et al., 2026b).

Longitudinal evidence on caregiving and health behaviours is also limited. To our knowledge, only one published study by Pfeifer et al. (2026a) has examined caregiving transitions and health behaviours across the whole adult lifecourse. This study used data from the UK Household Longitudinal Study (UKHLS) to model health behaviours before, during and after caregiving transitions. It found that transitioning into caregiving was associated with a decrease in physical inactivity and an increase in smoking, whereas transitioning out of caregiving was associated with an increase in physical inactivity (Pfeifer et al., 2026a). Other longitudinal studies were based on ageing cohorts of adults aged 50 and over and reported mixed findings. Physical activity increased among spousal caregivers in the US (Zan and Shin, 2022) and among men who provided care outside the household in Europe (Hiyoshi et al., 2023), whereas it decreased among women who provided 20 or more hours of care per week in Japan (Taniguchi et al., 2025). However, all of these studies examined transitions into or out of caregiving, in some cases by the hours of care provided, and did not consider changes in caregiving intensity within a caregiving episode. Hence, it remains unknown whether trajectories of caregiving intensity are associated with health behaviours.

It is the overarching aim of this study to investigate if and to what extent trajectories of caregiving intensity are predict subsequent behaviours among adults in the UK. The objectives are (1) to identify trajectories of caregiving intensity; (2) to examine whether these trajectories predict subsequent physical inactivity, fruit and vegetable consumption, problematic drinking and smoking; and (3) to examine if these associations differ by sex or lifecourse stage. As latent class analysis is an exploratory method, no formal hypothesis was formulated for the trajectories. However, based on caregiving role theory, it was expected that several trajectories would emerge with stable or increasing intensity, and that trajectories of decreasing intensity would be less common.

For the associations with health behaviours, four hypotheses were formulated. First, we hypothesised that higher-intensity and increasing trajectories would be associated with higher odds of physical inactivity and smoking and a lower fruit and vegetable consumption compared to stable low-intensity caregiving (H1), reflecting stress-related coping and time constraints. Second, higher-intensity trajectories were expected to be associated with lower odds of problematic drinking (H2), in line with previous evidence of a lower alcohol consumption among caregivers and the need to remain available to the care recipient (Gottschalk et al., 2020; Pfeifer et al., 2026a). Third, associations were expected to be less favourable among women (H3), given the gendered division of unpaid care (Lacey et al., 2019; Pinquart and Sörensen, 2006). Lastly, associations were expected to be stronger among younger adults (H4), for whom intensive caregiving is less socially normative and might conflict with education and early career (Koumoutzis et al., 2020; Letelier et al., 2026).

## 2. Methods

### 2.1 Study design and data

This study was a secondary analysis of Understanding Society, the UK Household Longitudinal Study (UKHLS) (University of Essex, 2023). UKHLS is a nationally representative household panel study that started in 2009 and recruited around 40,000 households using a stratified, clustered probability sample. All household members aged 16 and over are invited to participate in annual interviews. Participants provided informed consent, and the study received ethical approval from the University of Essex Ethics Committee.

Information on caregiving hours and place of care is collected at every wave of UKHLS. In contrast, physical activity, diet and alcohol consumption were only measured at waves 2, 5, 7, 9, 11 and 13, and the question format of these items changed from wave 7 onwards (Supplement 13). Therefore, caregiving data from waves 2 to 13 (fieldwork approximately 2010 to 2023) were used to identify trajectories of caregiving intensity, while baseline health behaviours were drawn from wave 2 or 5 and outcome health behaviours from waves 7, 9, 11 or 13. Wave 12 was not used for outcomes, as the physical activity and alcohol questions were only introduced part-way through fieldwork in response to the COVID-19 pandemic.

The study was reported in accordance with the STROBE guidelines (Vandenbroucke et al., 2007).

### 2.2 Participants

Participants were included if they (1) had a valid health behaviour measure at baseline (wave 2 or 5, see details in Measures); (2) had a valid health behaviour outcome in at least one follow-up wave wave (7, 9, 11); (3) had caregiving hours and place of care observed in at least two waves between baseline and outcome; and (4) had caregiving intensity observed in at least two consecutive waves. The last criterion was applied to capture changes in caregiving intensity within a caregiving episode, rather than an exit from and re-entry into caregiving that were separated by a gap.

### 2.3 Measures

#### 2.3.1 Independent variable

To obtain a comprehensive measure of caregiving intensity, a variable was derived that combined the place of care with the weekly hours of care. First, the place of care was based on two separate questions. Participants were asked whether they provided some regular service or help for any sick, disabled or elderly person not living with them, and participants who answered yes to this question only were categorised as caregivers outside the household. In an equivalent question, participants were asked whether there was anyone living with them who was sick, disabled or elderly whom they looked after or gave special help to, and participants who answered yes to this question were categorised as caregivers inside the household. Participants who answered yes to both questions were also categorised as caregivers inside the household, as caregiving inside the household was considered the more intensive setting. Second, participants who provided care were asked how many hours per week they spent in total looking after or helping everyone they cared for, both inside and outside the household. Responses were given in nine categories, which were recoded into four bands of low (0 to 9), medium (10 to 19), high (20 to 34) and very high (35 or more) hours of care per week. Third, the place of care was combined with these four bands, and the high and very high categories for caregiving outside the household were collapsed into one category due to small numbers. The final indicator therefore had seven categories at each wave, namely low, medium and high (20 or more hours) caregiving outside the household, and low, medium, high and very high caregiving inside the household (Supplement 1).

#### 2.3.2 Dependent variables

Four health behaviours were examined at the latest available outcome wave, which was wave 13, or wave 11, 9 or 7 for participants who left the study earlier. Physical inactivity was derived from the short form of the International Physical Activity Questionnaire (IPAQ) (Egeland et al., 2008), using definitions consistent with the UK Chief Medical Officers’ physical activity guidelines (Department of Health and Social Care, 2019). The short-form IPAQ has an acceptable test-retest reliability, but its correlation with accelerometer-based measures is low (Craig et al., 2003; Lee et al., 2011), and the accuracy of self-reported physical activity has been found to vary by sex and body mass index (Quinlan et al., 2021). However, when participants were classified as meeting or not meeting 150 minutes of moderate to vigorous physical activity per week, which is similar to the classification used in this study, self-reported and accelerometer-based measures agreed for 81.3% of participants (Lee et al., 2011). Participants were classified as physically active if they reported at least 75 minutes of vigorous activity, at least 150 minutes of moderate activity or a combination of both totalling at least 150 minutes per week, and as physically inactive otherwise. While dichotomising physical activity leads to a loss of information, these thresholds are well validated against major health outcomes, including all-cause mortality and cardiovascular disease (Arem et al., 2015; Bull et al., 2020; Lee et al., 2022).

Fruit and vegetable consumption was measured by asking participants on how many days in a usual week they ate fruit and vegetables and how many portions they ate on those days, from which the average number of daily portions was computed. Although self-reported diet is subject to recall and social desirability bias, brief fruit and vegetable instruments have shown an acceptable validity for population-level monitoring (Kim and Holowaty, 2003). Problematic drinking was assessed using the Alcohol Use Disorders Identification Test-Consumption (AUDIT-C), a validated three-item screening tool that assesses the frequency of drinking, the number of drinks on a typical drinking day and the frequency of binge drinking (Bradley et al., 2003; Bush et al., 1998). Scores range from 0 to 12, and participants with a score of 3 or more (women) or 4 or more (men) were classified as problematic drinkers, which is consistent with cut-offs used in previous research (Denham et al., 2020; Hernandez Chilatra et al., 2024). Smoking was assessed by asking participants whether they currently smoked cigarettes, and self-reported smoking status generally shows a high concordance with biochemical validation (Patrick et al., 1994). Full definitions and the question wording are provided in Supplement 1.

#### 2.3.3 Baseline health behaviours

As the health behaviour questions at waves 2 and 5 differed from those used from wave 7 onwards, harmonised baseline measures were not available, and the closest available measures were used instead. For physical inactivity, the number of days in the past four weeks with at least 30 minutes of walking was used (none, 1 to 2, 3 to 4, 5 to 6, every day). For fruit and vegetable consumption, the average number of daily portions at baseline was grouped into 0, 1 to 3, 4, and 5 or more portions. For problematic drinking, the frequency of alcohol consumption in the past year was used (none, monthly but less than weekly, 1 to 4 per week, 5 or more per week), and for smoking, smoking status at baseline was categorised as never, former or current smoking. Baseline was defined as wave 2 for participants who were first observed as caregivers at waves 2 to 4, and as wave 5 for those who were first observed as caregivers at wave 5 or later. This ensured that baseline health behaviours were measured before any observed change in caregiving intensity. Each baseline measure was associated with its corresponding outcome (Supplement 2).

#### 2.3.4 Confounders

Confounders were selected based on the existing literature and a directed acyclic graph (DAG) (Textor et al., 2016), which is provided in Supplement 3. All covariates were measured at baseline to avoid adjusting for factors on the causal pathway between caregiving trajectories and health behaviours. Demographic covariates included sex (men or women); age group, which represented four lifecourse stages, namely early adulthood (16 to 29), early mid-adulthood (30 to 49), late mid-adulthood (50 to 64) and late adulthood (65 and over); ethnicity (White, Black, Indian, Pakistani or Bangladeshi, and other Asian or other); cohabiting status (married or cohabiting vs. single, separated or widowed); household size (1, 2, 3 to 4, and 5 or more persons); and the number of own children aged under 16 in the household (0, 1, 2, and 3 or more). Socioeconomic covariates included the highest educational qualification (no qualification vs. GCSE, A-level or other vs. degree or higher); own occupational class, based on the three-class National Statistics Socio-economic Classification (managerial and professional, intermediate, and routine occupations), with an additional category for participants who were not in employment; employment status (full-time, part-time, or not in paid employment); and household income quintile, based on household income equivalised using the modified OECD scale. Health-related covariates included self-rated general health (excellent, very good or good vs. fair or poor), psychological distress, measured with the 12-item General Health Questionnaire (GHQ-12), and, for physical inactivity only, physical health functioning, measured with the physical component summary of the 12-item Short Form Survey (SF-12). Further, the wave at which the outcome was observed was included to account for period effects. Each model was adjusted for the corresponding health behaviour at baseline, but not for the other health behaviours. Full variable descriptions are provided in Supplement 1.

### 2.4 Statistical analysis

The analysis was performed in two steps. First, Latent Class Analysis (LCA), a method that groups individuals into unobserved or ‘hidden’ classes based on similar response patterns (Collins and Lanza, 2009), was used to identify subgroups of participants with similar trajectories of caregiving intensity, using the seven-category indicator of caregiving intensity at each of waves 2 to 13. LCA was performed using the poLCA package in R (Linzer and Lewis, 2011). To describe the whole sample and the latent classes, sequence index, state distribution and modal state plots were generated with the TraMineR package (Gabadinho et al., 2011), as shown in Figure 1 and Supplement 6.

**Figure 1:**
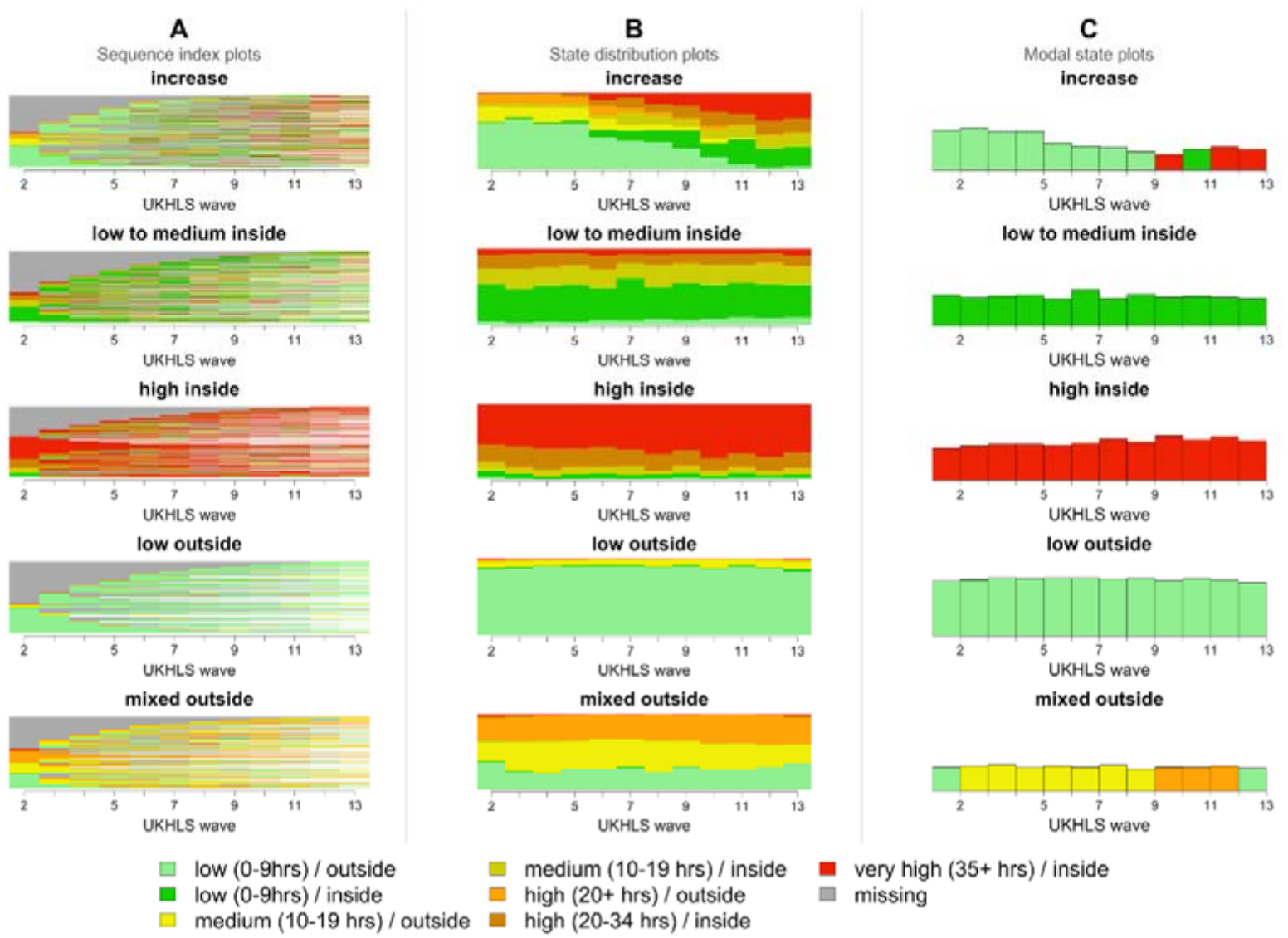
Caregiving intensity trajectories for the five-class solution across UKHLS waves 2 to 13 (n=8,556). Each row represents one latent class, shown as (A) sequence index plots of individual trajectories, (B) state distribution plots and (C) modal state plots. Missing states, including waves without caregiving, are shown in grey in (A) only.

The LCA was conducted in the following steps, based on the guidelines by Sinha et al. (2021) and Weller et al. (2020). First, models with one to eight classes were estimated and compared using the Bayesian information criterion (BIC), the sample-size-adjusted BIC (aBIC) and the consistent Akaike information criterion (cAIC), with lower values indicating a better model fit. An elbow plot was used to assess at which point improvements in model fit levelled off. Second, candidate solutions were examined for their theoretical interpretability, as classes that are conceptually meaningful are less likely to be artefacts of the sample or model (Jung and Wickrama, 2007). Third, the classification quality was assessed using the relative entropy, with values above 0.8 indicating a good class separation. Additionally, the matrix of average posterior probabilities was examined, in which diagonal values closer to one and off-diagonal values closer to zero indicate the level of separation between classes (Weller et al., 2020). Lastly, participants were assigned to the class with their highest posterior probability.

In the second step, the associations between class membership and each health behaviour were estimated using logistic regression for physical inactivity, problematic drinking and smoking, and linear regression for fruit and vegetable consumption, with the Low outside class as the reference category. Three models were estimated for each outcome. Model 1 was unadjusted, Model 2 was partially adjusted for the corresponding health behaviour at baseline, and Model 3 was additionally adjusted for selected confoudners as specified above. Interactions between class membership and sex, and between class membership and age group, were tested in separate models using Wald tests, and stratified analyses were planned where p≤0.05.

Data were cleaned in Stata (MP, Version 17), and the LCA, regression models and visualisations were performed in R (Version 4.4.1). Multiple imputation by chained equations was performed with the mice package (Van Buuren, 2018) to account for missing data due to item non-response. Ten imputed datasets were generated, with the number of imputations based on the fraction of missing information (Von Hippel, 2020), and estimates were pooled using Rubin’s rules. Details of the imputation model are provided in Supplement 4. All analyses accounted for the complex survey design of UKHLS using the survey package (Lumley, 2004). The analysis code is available at GitHub [*insert GitHub link after acceptance of paper*].

### 2.5 Sensitivity analysis

Two sensitivity analyses were performed for the LCA. First, to assess the inclusion criterion of consecutive observations, the LCA was repeated in a larger sample of 10,200 participants, which included participants without consecutive observations of caregiving intensity. Second, to assess whether the classes reflected changes within caregiving rather than transitions into and out of caregiving, the state distribution plots of the five classes were reproduced with waves without caregiving shown as a separate state. Additionally, a complete case analysis was performed, which is provided in Supplement 5.

### 2.6 Sample selection and missing data

Out of 87,966 UKHLS participants with caregiving status observed between waves 2 and 13, 26,280 provided care in at least one wave and 16,170 in at least two waves. After excluding participants with missing caregiving intensity (n=537), without baseline or outcome health behaviour data (n=5,433) and without caregiving intensity observed in at least two consecutive waves (n=1,644), the analytical sample comprised 8,556 participants (Supplement 3). Of these, between 7,299 (85.3%; problematic drinking) and 7,750 (90.6%; smoking) participants had complete data on the outcome, the corresponding baseline behaviour and all covariates. Missing data were most common in the GHQ-12, self-rated health and the SF-12 physical component summary, and, for problematic drinking, in drinking frequency at baseline. Participants with incomplete data differed from those with complete data in class membership, health behaviours and most covariates (Supplement 4). After multiple imputation, all 8,556 participants were included in the analysis, and estimates were pooled across the ten imputed datasets.

## 3. Results

### 3.1 Latent class analysis

The BIC was lowest for the five-class model, while the cAIC was lowest for the four-class model, with the five-class model a close second. The aBIC continued to decrease as classes were added (Table 1). The elbow plot showed that improvements in model fit levelled off after four classes (Supplement 7). Compared to the four-class model, which consisted of four stable classes, the five-class model added a class of increasing caregiving intensity, which is in line with the first implication of caregiving role theory. In contrast, the six-class model only added a further stable class (Supplement 8). The five-class model was therefore selected. For the five-class solution, the entropy was 0.81 and the average posterior probabilities of the assigned classes ranged from 0.82 to 0.92, which indicated an adequate classification (Supplement 7).

**Table 1:** Fit statistics of latent class models of caregiving intensity across UKHLS waves 2 to 13 (n=8,556). Models with one to eight latent classes were estimated using the seven-category caregiving intensity indicator at each wave. Lower values of BIC, aBIC and cAIC indicate better model fit, while entropy values closer to 1 indicate better class separation. The five-class model was selected based on fit statistics, classification diagnostics and theoretical interpretability.

| **Classes** | **Log-likelihood** | **BIC** | **aBIC** | **cAIC** | **Entropy** |
|---|---|---|---|---|---|
| 1 | -73,215.5 | 147,517.6 | 147,136.3 | 147,637.6 |  |
| 2 | -57,852.1 | 117,886.2 | 117,120.4 | 118,127.2 | 0.96 |
| 3 | -55,340.1 | 113,957.9 | 112,807.6 | 114,319.9 | 0.88 |
| 4 | -53,130.3 | 110,633.8 | 109,098.9 | 111,116.8 | 0.85 |
| 5 (selected) | -52,524.4 | 110,517.7 | 108,598.3 | 111,121.7 | 0.81 |
| 6 | -52,025.8 | 110,616.1 | 108,312.2 | 111,341.1 | 0.76 |
| 7 | -51,532.7 | 110,725.4 | 108,036.9 | 111,571.4 | 0.73 |
| 8 | -51,130.6 | 111,016.9 | 107,943.9 | 111,983.9 | 0.77 |

Notes: BIC=Bayesian information criterion; aBIC=sample-size-adjusted BIC; cAIC=consistent Akaike information criterion.

Figure 1 presents the five-class solution from the LCA using sequence index, state distribution and modal state plots, and the class definitions are summarised in Supplement 9. Four of the five classes were stable over time. The Low outside class (50.8%) mainly provided low hours of care outside the household throughout their caregiving trajectory, while the Mixed outside class (11.4%) also remained outside the household throughout but moved between low, medium and higher hours of care across waves. The Low to medium inside class (17.8%) mainly provided low to medium hours of care inside the household across waves, and the High inside class (15.1%) mainly provided high or very high hours of care inside the household in most waves. Only one class, the Increase class (5.0%), started with low hours of care outside the household and moved to high hours of care inside the household, with the modal state changing from around wave 10.

### 3.3 Descriptive statistics

Table 2 presents the characteristics of the sample by latent class. Classes differed in all characteristics apart from mean age. Caregivers in the High inside class were the most disadvantaged. Compared to the Low outside class, they were more likely to have no educational qualifications (24.2% vs. 8.3%), to be out of paid employment (68.3% vs. 33.3%), to be in the lowest household income quintile (24.3% vs. 12.9%) and to report fair or poor health (34.7% vs. 14.3%). Further, they had the highest psychological distress and the lowest physical health functioning at baseline. The Low outside and Mixed outside classes were concentrated in late mid-adulthood, while both classes inside the household included larger proportions of the youngest and oldest age groups. Women made up the majority of the High inside (63.3%) and Mixed outside (70.8%) classes, while the Low to medium inside class was the only class with more men than women (51.0%). The Increase class fell between the other classes for most characteristics and had the highest proportion of participants who were married or cohabiting (82.0%). Baseline health behaviours followed a similar pattern, as caregivers in the High inside class were most likely to report no days of walking for at least 30 minutes (36.7%) and current smoking (26.4%) at baseline, and least likely to eat five or more portions of fruit and vegetables per day (21.2%).

**Table 2:** Characteristics of the analytical sample overall and by latent class of caregiving intensity (n=8,556). The first row shows unweighted numbers of participants with weighted percentages. Weighted column percentages are shown for categorical variables and means with standard deviations (SD) for continuous variables. All estimates account for the complex survey design of UKHLS and are pooled across ten imputed datasets.

| **Characteristic** | **Overall** | **Low outside** | **Mixed outside** | **Low to medium inside** | **High inside** | **Increase** | **p** |
|---|---|---|---|---|---|---|---|
| Unweighted n (weighted %) | 8,556 (100) | 4,235 (50.8) | 1,078 (11.4) | 1,491 (17.8) | 1,318 (15.1) | 434 (5.0) |  |
| *Outcomes at follow-up* |  |  |  |  |  |  |  |
| Physical activity at follow-up, % |  |  |  |  |  |  | <0.001 |
| Active | 45.4 | 50.2 | 45.5 | 40.8 | 33.6 | 45.3 |  |
| Inactive | 54.6 | 49.8 | 54.5 | 59.2 | 66.4 | 54.7 |  |
| Fruit and vegetable consumption at follow-up, portions/day, mean (SD) | 3.7 (2.2) | 4.0 (2.1) | 3.8 (2.3) | 3.4 (2.0) | 3.3 (2.2) | 3.7 (2.3) | <0.001 |
| Problematic drinking at follow-up, % |  |  |  |  |  |  | <0.001 |
| No | 53.3 | 46.4 | 55.7 | 61.4 | 64.0 | 59.2 |  |
| Yes | 46.7 | 53.6 | 44.3 | 38.6 | 36.0 | 40.8 |  |
| Smoking at follow-up, % |  |  |  |  |  |  | <0.001 |
| Non-smoker | 86.1 | 89.4 | 82.7 | 84.0 | 79.2 | 87.5 |  |
| Current smoker | 13.9 | 10.6 | 17.3 | 16.0 | 20.8 | 12.5 |  |
| *Health behaviours at baseline* |  |  |  |  |  |  |  |
| Days walking 30+ minutes in past four weeks, % |  |  |  |  |  |  | <0.001 |
| None | 25.9 | 20.5 | 26.2 | 32.0 | 36.7 | 25.1 |  |
| 1 to 2 | 35.3 | 38.0 | 34.9 | 31.9 | 31.0 | 34.2 |  |
| 3 to 4 | 13.0 | 14.8 | 12.0 | 11.2 | 9.5 | 13.8 |  |
| 5 to 6 | 9.9 | 10.3 | 11.3 | 8.8 | 9.2 | 9.2 |  |
| Every day | 15.9 | 16.3 | 15.6 | 16.1 | 13.6 | 17.8 |  |
| Fruit and vegetable portions per day, % |  |  |  |  |  |  | <0.001 |
| 0 | 0.9 | 0.5 | 0.9 | 1.4 | 1.6 | 1.4 |  |
| 1 to 3 | 54.1 | 50.8 | 54.5 | 58.1 | 60.6 | 52.3 |  |
| 4 | 18.9 | 20.2 | 17.4 | 18.1 | 16.6 | 19.5 |  |
| 5 or more | 26.0 | 28.5 | 27.1 | 22.4 | 21.2 | 26.8 |  |
| Alcoholic drinks, % |  |  |  |  |  |  | <0.001 |
| None | 12.1 | 8.3 | 14.7 | 15.7 | 18.4 | 13.5 |  |
| Monthly, less than weekly | 33.7 | 30.3 | 34.8 | 36.6 | 39.3 | 36.7 |  |
| 1 to 4 per week | 40.0 | 45.9 | 38.2 | 33.3 | 30.4 | 36.9 |  |
| 5 or more per week | 14.2 | 15.4 | 12.4 | 14.4 | 11.9 | 12.9 |  |
| Smoking status, % |  |  |  |  |  |  | <0.001 |
| Never | 42.7 | 44.8 | 40.6 | 44.1 | 36.1 | 40.3 |  |
| Former | 39.1 | 40.7 | 36.4 | 37.5 | 37.5 | 39.6 |  |
| Current | 18.2 | 14.5 | 23.0 | 18.4 | 26.4 | 20.1 |  |
| *Characteristics at baseline* |  |  |  |  |  |  |  |
| Age group, % |  |  |  |  |  |  | <0.001 |
| 16 to 29 | 8.1 | 6.4 | 4.9 | 16.0 | 7.9 | 5.2 |  |
| 30 to 49 | 31.5 | 31.2 | 32.4 | 28.3 | 35.2 | 33.4 |  |
| 50 to 64 | 38.5 | 43.9 | 47.9 | 28.4 | 25.3 | 37.7 |  |
| 65 and over | 21.9 | 18.5 | 14.7 | 27.4 | 31.6 | 23.7 |  |
| Sex, % |  |  |  |  |  |  | <0.001 |
| Men | 41.7 | 43.0 | 29.2 | 51.0 | 36.7 | 38.9 |  |
| Women | 58.3 | 57.0 | 70.8 | 49.0 | 63.3 | 61.1 |  |
| Highest qualification, % |  |  |  |  |  |  | <0.001 |
| No qualification | 13.0 | 8.3 | 12.6 | 17.0 | 24.2 | 13.0 |  |
| GCSE, A-level or other | 52.7 | 51.6 | 55.8 | 52.6 | 53.0 | 55.5 |  |
| Degree or higher | 34.4 | 40.1 | 31.7 | 30.4 | 22.9 | 31.4 |  |
| Ethnicity, % |  |  |  |  |  |  | <0.001 |
| White | 95.1 | 96.4 | 94.9 | 92.1 | 94.4 | 95.9 |  |
| Black | 1.3 | 1.0 | 1.7 | 1.8 | 1.8 | 0.5 |  |
| Indian | 1.2 | 1.0 | 0.8 | 2.2 | 1.2 | 1.1 |  |
| Pakistani or Bangladeshi | 1.3 | 0.6 | 1.4 | 2.9 | 1.5 | 1.5 |  |
| Other Asian or other | 1.1 | 1.0 | 1.2 | 1.1 | 1.1 | 1.0 |  |
| Occupational class, % |  |  |  |  |  |  | <0.001 |
| Not employed | 45.4 | 35.5 | 45.7 | 50.7 | 71.3 | 48.4 |  |
| Managerial and professional | 23.4 | 30.3 | 20.5 | 18.7 | 8.1 | 22.9 |  |
| Intermediate | 13.0 | 15.4 | 14.4 | 11.6 | 6.1 | 11.5 |  |
| Routine | 18.1 | 18.7 | 19.3 | 19.0 | 14.5 | 17.3 |  |
| Equivalised household income quintile, % |  |  |  |  |  |  | <0.001 |
| 1 (lowest) | 16.8 | 12.9 | 21.2 | 17.9 | 24.3 | 19.6 |  |
| 2 | 20.2 | 16.2 | 20.5 | 26.3 | 26.7 | 18.8 |  |
| 3 | 20.3 | 19.1 | 19.3 | 21.7 | 24.3 | 17.8 |  |
| 4 | 20.8 | 22.8 | 18.8 | 20.0 | 16.3 | 21.3 |  |
| 5 (highest) | 21.9 | 28.9 | 20.2 | 14.1 | 8.3 | 22.5 |  |
| Employment status, % |  |  |  |  |  |  | <0.001 |
| Not in paid employment | 42.9 | 33.3 | 43.2 | 48.2 | 68.3 | 44.0 |  |
| Full-time | 39.8 | 47.5 | 37.3 | 37.6 | 19.2 | 36.6 |  |
| Part-time | 17.3 | 19.2 | 19.6 | 14.2 | 12.5 | 19.4 |  |
| Children under 16 in household, % |  |  |  |  |  |  | <0.001 |
| 0 | 76.3 | 77.6 | 78.2 | 78.9 | 68.0 | 74.1 |  |
| 1 | 10.4 | 10.6 | 11.8 | 9.1 | 10.3 | 9.2 |  |
| 2 | 9.1 | 9.3 | 7.2 | 7.5 | 11.2 | 10.2 |  |
| 3 or more | 4.3 | 2.5 | 2.7 | 4.5 | 10.4 | 6.5 |  |
| Cohabiting status, % |  |  |  |  |  |  | <0.001 |
| Single, separated or widowed | 27.2 | 27.5 | 39.1 | 26.4 | 21.3 | 18.0 |  |
| Married or cohabiting | 72.8 | 72.5 | 60.9 | 73.6 | 78.7 | 82.0 |  |
| Self-rated health, % |  |  |  |  |  |  | <0.001 |
| Excellent, very good or good | 79.0 | 85.7 | 76.2 | 74.2 | 65.3 | 75.4 |  |
| Fair or poor | 21.0 | 14.3 | 23.8 | 25.8 | 34.7 | 24.6 |  |
| Household size, % |  |  |  |  |  |  | <0.001 |
| 1 | 12.5 | 17.8 | 27.1 | 0.3 | 0.6 | 4.4 |  |
| 2 | 41.0 | 38.6 | 35.2 | 44.1 | 46.5 | 49.9 |  |
| 3 to 4 | 36.8 | 36.8 | 31.6 | 41.0 | 37.8 | 31.5 |  |
| 5 or more | 9.7 | 6.8 | 6.0 | 14.6 | 15.1 | 14.2 |  |
| Age, mean (SD) | 52.6 (14.6) | 52.7 (15.0) | 52.6 (12.4) | 51.3 (18.4) | 53.6 (17.0) | 53.5 (14.5) | 0.082 |
| GHQ-12, mean (SD) | 11.7 (5.7) | 10.9 (5.1) | 12.4 (6.3) | 11.9 (5.7) | 13.6 (6.7) | 11.7 (5.7) | <0.001 |
| SF-12 physical component summary, mean (SD) | 49.2 (10.8) | 51.0 (9.5) | 48.7 (10.8) | 47.6 (11.4) | 46.2 (12.3) | 48.2 (11.6) | <0.001 |

Notes: P-values are based on design-adjusted chi-squared tests for categorical variables and Wald tests for continuous variables across the five classes. Percentages may not add up to 100 due to rounding. SD=standard deviation.

### 3.4 Associations between latent classes and health behaviours

Figure 2 presents the results of the three models for each outcome compared to the Low outside class, and the full model results are provided in Supplement 10.

**Figure 2:**
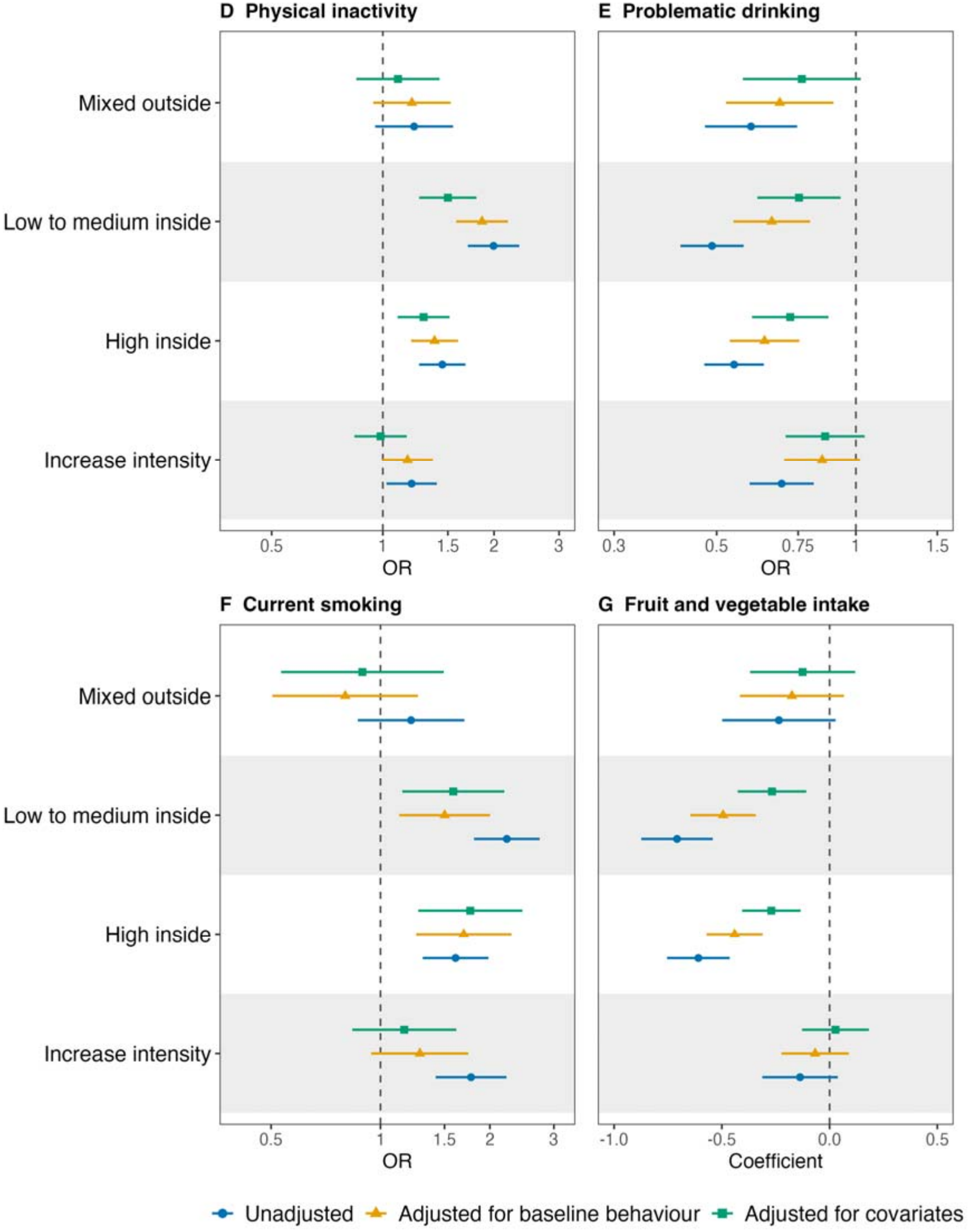
Associations between latent class of caregiving intensity and physical inactivity (A), problematic drinking (B), current smoking (C) and fruit and vegetable consumption (GD compared to the Low outside class. Estimates are odds ratios (A to C, log scale) or linear regression coefficients in portions per day (D) with 95% confidence intervals for the three models described in Section 2.4.

In unadjusted models, the Mixed outside, Low to medium inside and High inside classes had higher odds of being physically inactive compared to the Low outside class. After adjustment for selected confounders, caregivers in the Low to medium inside (OR=1.32, 95% CI: 1.12/1.55) and High inside classes (OR=1.48, 95% CI: 1.24/1.77) still had higher odds of physical inactivity, whereas the association for the Mixed outside class attenuated (OR=0.98, 95% CI: 0.83/1.15). The Increase class did not differ from the Low outside class in any of the models (OR=1.11, 95% CI: 0.87/1.42 in Model 3).

Regarding problematic drinking, all classes had lower odds of problematic drinking compared to the Low outside class in unadjusted models, and these associations attenuated after partial adjustment for drinking frequency at baseline. After adjustment for selected confounders, lower odds of problematic drinking remained for the Low to medium inside (OR=0.71, 95% CI: 0.59/0.85) and High inside classes (OR=0.75, 95% CI: 0.61/0.93), but not for the Mixed outside (OR=0.86, 95% CI: 0.71/1.04) and Increase classes (OR=0.77, 95% CI: 0.57/1.04).

In view of smoking, the Mixed outside, Low to medium inside and High inside classes had higher odds of being a current smoker compared to the Low outside class in unadjusted models. After partial adjustment for smoking status at baseline, the association for the Mixed outside class attenuated and was no longer statistically significant, which remained the case after adjustment for selected confounders (OR=1.19, 95% CI: 0.86/1.65). The Increase class did not differ from the Low outside class in any of the models (OR=0.90, 95% CI: 0.54/1.51 in Model 3). In contrast, the Low to medium inside (OR=1.75, 95% CI: 1.26/2.42) and High inside classes (OR=1.58, 95% CI: 1.14/2.19) still had higher odds of smoking after adjustment for selected confounders. As these models were adjusted for smoking status at baseline, this suggests that caregivers inside the household had higher odds of smoking at follow-up compared to caregivers in the Low outside class with the same smoking status at baseline.

Regarding fruit and vegetable consumption, both classes inside the household consumed fewer daily portions compared to the Low outside class in all models. After adjustment for selected confounders, the Low to medium inside and High inside classes both consumed around 0.3 fewer portions per day (β=−0.3, 95% CI: −0.4/−0.1), while the differences for the Mixed outside (β=0.0, 95% CI: −0.1/0.2) and Increase classes (β=−0.1, 95% CI: −0.4/0.1) were small and not statistically significant.

In summary, both classes of those caring inside the household were associated with all four health behaviours in the same direction (more inactivity and smoking, less problematic drinking) and with estimates of a similar size after adjustment for selected confounders, despite their differences in the hours of care. In contrast, neither the Mixed outside class nor the Increase class differed from the Low outside class after adjustment.

### 3.5 Effect modification

There was no evidence that the associations were modified by sex (physical inactivity p=0.12; fruit and vegetable consumption p=0.95; problematic drinking p=0.72; smoking p=0.46) or by age group (p=0.39, p=0.60, p=0.68 and p=0.29, respectively; Supplement 11).

### 3.6 Sensitivity analysis

Including participants without consecutive observations of caregiving intensity (n=10,200) resulted in a poorer model fit, a lower entropy (0.78 for the five-class solution) and more classification uncertainty (Supplement 12), which supported the stricter inclusion criterion in the main analysis. When waves without caregiving were shown as a separate state, the classes still differed mainly in the hours and place of care rather than in the timing of waves without caregiving. This suggests the interpretation of the classes as trajectories of caregiving intensity rather than of transitions into and out of caregiving (Supplement 12).

## 4. Discussion

This study identified five trajectories of caregiving intensity based on hours and place of care across 12 annual waves of the UKHLS. Most trajectories were stable, and only one trajectory represented an increase from low-intensity caregiving outside the household to high-intensity caregiving inside the household. The first hypothesis, which proposed that higher-intensity and increasing trajectories would be associated with less favourable health behaviours, was partly supported. Caregivers inside the household had higher odds of physical inactivity and smoking and a lower fruit and vegetable consumption compared to caregivers who provided low-intensity care outside the household, regardless of the hours of care. However, caregivers who provided higher hours of care outside the household and caregivers whose caregiving intensity increased did not differ from this group after adjustment. In line with the second hypothesis, caregivers inside the household had lower odds of problematic drinking.

Contrary to the fourth hypothesis, there was no evidence that the associations differed by lifecourse stage, although caregiving in early adulthood is less normative and might conflict with education and early career (Koumoutzis et al., 2020; Letelier et al., 2026). However, interaction tests might have had limited power to detect such differences, and as lifecourse stage was measured at baseline, some participants moved into a later lifecourse stage during the observation period. Hence, the absence of differences by lifecourse stage should be interpreted with caution.

The trajectories were only partly in line with the expectations based on caregiving role theory (Montgomery et al., 2007). As expected, a class of increasing intensity emerged. However, this class was small and most caregivers followed stable trajectories, although the theory describes increasing demands over the caregiving career. Further,, no class of decreasing intensity emerged. This contrasts with a retrospective Dutch study that identified a trajectory of decreasing care demands and intensity (Verbakel and Glijn, 2025), and with census evidence from England and Wales, where some heavy caregivers became light caregivers over a decade, although this was less common than the reverse (Vlachantoni et al., 2016). This might be explained by decreases in caregiving intensity being rare within a caregiving episode. Care needs tend to remain stable or increase over time, for example with the progression of dementia, and poorer cognition, behavioural symptoms, functional impairment and caregiver burden are among the main reasons for a move to institutional care (Afram et al., 2014; Toot et al., 2017). Hence, an improvement in the condition of the care recipient, which might allow caregiving to continue at a lower intensity, is likely to be less common. Besides, caregiving role theory does not consider recovery of the care recipient a common end of the caregiving career (Bruhn and Rebach, 2014; Montgomery et al., 2007).

The contrast with previous studies might also reflect differences in study design. Retrospective reports might be affected by recall bias in the timing and amount of care, while census data ten years apart cannot show whether a decrease occurred within one caregiving episode. In contrast, annual prospective data capture changes in caregiving more precisely, although only within the study period (Chin and Lin, 2026). Further, the trajectories in this study only described the intensity of care while participants provided care. Hence, a decrease in intensity that ended in an exit from caregiving, which is frequent in UKHLS (Petrillo and Bennett, 2022; Pfeifer et al., 2026b), would not appear as a decrease in this study. It is also possible that decreases occurred in too few participants to form a separate class.

Apart from the Increase class, caregivers in each class provided care either inside or outside the household throughout the observation period, with little movement between the two settings. This suggests that the place of care is a relatively stable feature of the caregiving arrangement, which is distinct from the hours of care. The Increase class was the only class in which caregivers moved between the two settings, and this movement occurred in one direction only, from outside to inside the household and from lower to higher hours of care. This pattern is in line with the third phase of caregiving role theory, in which caregiving becomes the dominant aspect of the relationship between caregiver and care recipient (Bruhn and Rebach, 2014; Montgomery et al., 2007).

It is noteworthy that both classes of those caring inside the household (low to middle inside & high inside) were very similar in their health behaviours, even though the Low to medium inside class reported hours of care similar to the Low outside class. There are two possible explanations, which are not mutually exclusive. First, caregivers inside the household might underestimate the time they spend caring, as care is part of the daily routines of a shared household and might be perceived as part of their normative role within the family (Sundström et al., 2018; Ugargol and Bailey, 2018). A Swedish study found that female caregivers in particular underestimated the time spent caring for someone in the same household (Flyckt et al., 2011), and if this is the case, reported hours might underestimate the demands of caregiving inside the household. Second, caregiving inside the household might involve demands that are not well captured by hours of care. Caregivers who live with the care recipient are more likely to provide personal care (Elmore et al., 2026; Skinner and Sogstad, 2022), need to remain attentive to the needs of the care recipient between episodes of active care (Abreu et al., 2018; Kim et al., 2011) and have fewer opportunities to take a break (Caputo et al., 2016; Reynolds and James, 2021). From the perspective of the stress process model, these continuous demands might represent a chronic stressor (Pearlin et al., 1990). Based on the COM-B model, they might also reduce the opportunity and, through fatigue, the capability to remain physically active and to maintain a healthy diet (Michie et al., 2011).

These findings can also be interpreted in view of role strain and role enhancement (Borges et al., 2024; Cho et al., 2024; Song et al., 2017). The more favourable health behaviours among caregivers who provided low-intensity care outside the household are in line with this perspective, and a similar inverted U-shaped relationship has been found for other unpaid roles such as volunteering (Grant and Schwartz, 2011; Windsor et al., 2008).

The higher odds of physical inactivity among caregivers inside the household contrast with previous findings using the same data. Transitioning into caregiving was associated with lower odds of physical inactivity (Pfeifer et al., 2026a), and caregivers who repeatedly entered and left caregiving were less likely to be physically inactive (Pfeifer et al., 2026b). In both studies, incidental activity from physical care tasks was considered a possible explanation, as the IPAQ does not distinguish between caregiving-related and leisure-time activity, and task-related activity might not have the same health benefits as leisure-time activity (Coenen et al., 2018; Holtermann et al., 2018). The contrasting findings might be explained by the comparison group. The previous studies compared caregivers to non-caregivers, whereas the present study compared caregivers with different trajectories of caregiving intensity, with caregivers who provided low-intensity care outside the household as the reference group. It is therefore possible that caregivers inside the household are more physically active than non-caregivers but less active than caregivers who provide low-intensity care outside the household.

The higher odds of smoking among caregivers inside the household are in line with the stress process model, which suggests that smoking might be used to cope with the stress of caregiving (Pearlin et al., 1990). This finding also adds to evidence that transitioning into caregiving, particularly into high-intensity caregiving and caregiving inside the household, is associated with an increased probability of smoking (Pfeifer et al., 2026a). In view of diet, caregivers inside the household consumed around 0.3 fewer portions of fruit and vegetables per day compared to the Low outside class, which is a difference of small magnitude that might be less significant from a public health perspective.

In contrast to the other health behaviours, caregivers inside the household had lower odds of problematic drinking, which is in line with cross-sectional evidence of a lower alcohol consumption among caregivers (Gottschalk et al., 2020). One longitudinal study, also using UKHLS data, found that high-intensity caregivers had lower levels of problematic drinking before, during and after entering caregiving, which was not related to the transition itself (Pfeifer et al., 2026a). Other population-based longitudinal studies found no overall change in alcohol consumption (Hiyoshi et al., 2023) or an increase in heavy drinking that was limited to men providing few hours of care (Taniguchi et al., 2025). From a theoretical perspective, lower problematic drinking might reflect the need to remain available and alert for the care recipient and fewer opportunities for social drinking (Gottschalk et al., 2020; Kearns et al., 2017). It might also reflect a so-called ‘healthy carer’ selection effect (Bertrand et al., 2012; Lyons et al., 2015), which is supported by the considerable attenuation of the association after partial adjustment for drinking frequency at baseline. Hence, lower problematic drinking among caregivers inside the household should be interpreted with caution, as it might reflect the challenges of caregiving rather than a health benefit.

Contrary to the first hypothesis, caregivers whose caregiving intensity increased did not differ from the Low outside class after adjustment, which is surprising given the differences between caregivers inside and outside the household. A possible explanation is that te estimates for this class were less precise as it was smaller than the other classes. This finding should therefore be interpreted as inconclusive rather than as evidence of no association.

Taken together, these findings contribute to the theoretical understanding of caregiving intensity and health behaviours in three ways. First, the findings provide empirical support for caregiving role theory, as most caregivers followed stable trajectories and a class of increasing intensity emerged, whereas no class of decreasing intensity emerged, which suggests that decreases in caregiving intensity within a caregiving episode are rare. Second, the findings suggest that the place of care is a dimension of caregiving intensity in its own right, as caregiving inside the household was associated with less favourable health behaviours regardless of the hours of care. Third, the findings suggest that caregiving is not linked to health behaviours through a single mechanism, as different health behaviours appear to be shaped by different combinations of role strain, role enhancement, stress-related coping and selection.

### 4.1 Implications

For lifecourse research on caregiving, these findings suggest that caregiving inside the household should be considered as a dimension of caregiving intensity rather than only as a covariate, and that reported hours of care alone might not reflect caregiving intensity accurately. Where information on care tasks is not available, the combination of hours and place of care is a simple approach that can be applied to routinely collected panel data. Besides, prospectively collected annual data can complement retrospective life-history studies of caregiving (Chin and Lin, 2026; Verbakel and Glijn, 2025). Further, as the associations did not differ by lifecourse stage, the place of care might be relevant to the health behaviours of caregivers across adulthood rather than only in later life.

In view of policy, support for caregivers in the UK is largely based on the hours of care provided. For example, Carer’s Allowance, which is the main UK benefit for caregivers, requires at least 35 hours of care per week (Gulland, 2024), although declines in mental health have been observed from 20 hours of care per week (Lacey et al., 2023; Xue et al., 2025). The present findings add that less favourable health behaviours were already present among caregivers inside the household who reported far fewer hours of care. More generally, definitions of caregiving intensity that are based on hours alone, whether in eligibility rules or in research, might underestimate the care provided by caregivers inside the household. The place of care might therefore be a useful additional criterion to identify caregivers who would benefit from support to maintain their own health.

The higher odds of smoking among caregivers inside the household provide the most direct basis for intervention, and smoking cessation support could be integrated into existing support programmes for caregivers. However, as these health behaviours might reflect the demands of caregiving inside the household, individual-level behavioural interventions alone are unlikely to be sufficient. Structural support such as respite care, financial support and flexible working arrangements might therefore be needed to create conditions in which caregivers can maintain healthy behaviours (Costa-Font et al., 2023).

Future studies that collect information on care tasks from caregivers both inside and outside the household would help to clarify why caregiving inside the household is associated with less favourable health behaviours. Besides, further qualitative studies are needed to understand the underlying mechanisms, for example why caregivers who provide high-intensity care inside the household are less likely to drink problematically.

### 4.2 Strengths and limitations

This study has several limitations. First, participants were assigned to their most likely class, which does not account for classification uncertainty, although this is unlikely to have biased the estimates substantially given an entropy of 0.81. Second, all measures were self-reported and might be affected by recall and social desirability bias, and caregivers inside the household might underreport their hours of care. Third, as the health behaviour questions changed at wave 7, baseline health behaviours were adjusted for using the closest available measures, and residual confounding is therefore possible. However, this was preferred to omitting baseline adjustment or restricting the trajectories to waves 7 to 13. Fourth, the physical activity measure did not distinguish caregiving-related from leisure-time activity, and dichotomising physical inactivity might have obscured changes in activity that did not cross the threshold of the guidelines. Fifth, problematic drinking was defined by AUDIT-C cut-offs, and changes in alcohol consumption that did not cross these thresholds were therefore not captured. Sixth, information on care tasks was only available for caregivers inside the household and was therefore not used. Seventh, although the inclusion criterion of caregiving in at least two consecutive waves was intended to capture changes within one caregiving episode, it is possible that some individual trajectories comprised several caregiving episodes rather than one single episode. Eighth, UKHLS had lost 64.5% of its initial sample by wave 13 (Cabrera-Álvarez and Lynn, 2023). Although attrition patterns are comparable to those of other longitudinal studies (Benzeval et al., 2023), participants were required to have a valid outcome in at least one follow-up wave, and selective attrition, might have biased the estimates. Besides, the relationship between caregiver and care recipient was not examined, although the quality and reciprocity of this relationship might be more relevant to caregiver outcomes than its type (Godwin et al., 2013; Nance et al., 2016; Quinn et al., 2012; Sebern et al., 2016; Taurisano et al., 2022). Lastly, baseline health behaviours were measured before the trajectories and outcomes at the end of the observation period, which establishes temporal ordering. However, residual confounding and the selection of healthier individuals into particular caregiving arrangements cannot be ruled out.

Despite these limitations, this study has several strengths. Most notably, it used a large, nationally representative panel study with up to 12 annual prospective observations of caregiving and a measure of caregiving intensity that combines hours and place of care for caregivers inside and outside the household. Several bias reduction techniques were employed, such as adjustment for baseline health behaviours, multiple imputation and accounting for the complex survey design of UKHLS, and the sensitivity analyses supported the robustness of the latent classes. Nonetheless, as with all observational research, causality cannot be assumed.

## 5. Conclusion

This study used prospective longitudinal data to examine trajectories of caregiving intensity, combining hours and place of care, and their associations with health behaviours across the adult lifecourse. It was found that most trajectories were stable and that only a small group of caregivers moved from low-intensity caregiving outside the household to high-intensity caregiving inside the household. Caregivers inside the household had less favourable physical activity, diet and smoking behaviours but lower odds of problematic drinking compared to caregivers who provided low-intensity care outside the household, regardless of the hours of care they reported. Hence, research and policy that define caregiving intensity by hours of care alone might not identify caregivers inside the household who are at a higher risk of unfavourable health behaviours. The place of care should therefore be considered when targeting support for caregivers.

## Ethical approval

The University of Essex Ethics Committee has approved all data collection on Understanding Society main study and innovation panel waves, including asking consent for all data linkages except to health records. Requesting consent for health record linkage was approved at Wave 1 by the National Research Ethics Service (NRES) Oxfordshire REC A (08/H0604/124), at BHPS Wave 18 by the NRES Royal Free Hospital & Medical School (08/H0720/60) and at Wave 4 by NRES Southampton REC A (11/SC/0274). Approval for the collection of biosocial data by trained nurses in Waves 2 and 3 of the main survey was obtained from the National Research Ethics Service (Understanding Society – UK Household Longitudinal Study: A Biosocial Component, Oxfordshire A REC, Reference: 10/H0604/2).No additional ethical approval was required for this secondary analysis of anonymised data.

## Declaration of competing interest

There are no competing interests to declare.

## Data Availability Statement

This study uses data from the UK Household Longitudinal Study (UKHLS), which is publicly available through the UK Data Service (https://ukdataservice.ac.uk) under standard access conditions. The analytical code used for this study can be made available through GitHub upon acceptance of the paper for publication.

## Funding

This project is funded by the UK Economic and Social Research Council (ESRC) through the UBEL-DTP (UCL, Bloomsbury and East London Doctoral Training Partnership) and is registered under the grant reference ES/P000592/1. The funder was not involved in project design, analysis or write up of findings. AM and BX were supported by funding through the Joint Programming Initiative More Years, Better Lives (JPI MYBL) from the UK Economic and Social Research Council (ES/W001454/1). AM, BX and EP are supported by UK Economic and Social Research Council funding for Equalise: ESRC Centre for Lifecourse Health Equity (ES/Z504270/1).

## AI Declaration

During the preparation of this work, the authors used Claude (Anthropic) to assist with restructuring and editing the text and with writing code for the figures. After using this tool, the authors reviewed and edited the content as needed and take full responsibility for the content of the published article.

## Declaration of Competing Interests

The authors declare no competing interests.

## Notes

### Competing Interest Statement

The authors have declared no competing interest.

### Author Declarations

The University of Essex Ethics Committee has approved all data collection on Understanding Society main study and innovation panel waves, including asking consent for all data linkages except to health records. Requesting consent for health record linkage was approved at Wave 1 by the National Research Ethics Service (NRES) Oxfordshire REC A (08/H0604/124), at BHPS Wave 18 by the NRES Royal Free Hospital & Medical School (08/H0720/60) and at Wave 4 by NRES Southampton REC A (11/SC/0274). Approval for the collection of biosocial data by trained nurses in Waves 2 and 3 of the main survey was obtained from the National Research Ethics Service (Understanding Society, UK Household Longitudinal Study: A Biosocial Component, Oxfordshire A REC, Reference: 10/H0604/2).No additional ethical approval was required for this secondary analysis of anonymised data.

