## Supplement for "Trajectories of unpaid caregiving intensity and health behaviours across the lifecourse in the UK"

#### Table of Contents



***S1: Variable definition ... 2***

***S2: Baseline health behaviours ... 4***

***S2: DAG ... 6***

***S3: Sample size ... 7***

***S4: Missing data and multiple imputation ... 9***

***S5: Complete case analysis ... 12***

***S6: Sequence analysis plots ... 13***

***S7: Fit statistics ... 14***

***S8: Posterior probabilities ... 15***

***S9: Class definitions ... 18***

***S10: Full result tables ... 19***

***S11: Interactions ... 25***

***S12: Sensitivity analyses ... 26***

***S12: UKHLS content plan ... 29***

***References for Supplement ... 30***

### S1: Variable definition

**Table S.1:** Variable description; UKHLS, UK Household Longitudinal Study; LCA, latent class analysis; IPAQ, International Physical Activity Questionnaire; AUDIT-C, Alcohol Use Disorders Identification Test-Consumption; NS-SEC, National Statistics Socio-economic Classification; OECD, Organisation for Economic Co-operation and Development; GHQ-12, 12-item General Health Questionnaire; SF-12 PCS, 12-item Short Form Survey Physical Component Summary

| Variable | Definition |
| --- | --- |
| ***Caregiving intensity*** | |
| Place of care | Participants were asked whether anyone living with them was sick, disabled or elderly whom they looked after or gave special help to (caregiving inside the household), and whether they provided some regular service or help for any sick, disabled or elderly person not living with them (caregiving outside the household). Participants who answered yes to both questions provided care both inside and outside the household. |
| Hours of care | Participants who provided care were asked how many hours they spent each week looking after or helping everyone they cared for, both inside and outside the household. The nine response categories (0 to 4, 5 to 9, 10 to 19, 20 to 34, 35 to 49, 50 to 99, 100 or more hours or continuous care, varies under 20 hours, varies over 20 hours) were grouped into low (0 to 9 hours), medium (10 to 19 hours, including varies under 20 hours), high (20 to 34 hours) and very high (35 or more hours, including varies over 20 hours). Participants whose hours varied below 20 hours were assigned to the medium band and those whose hours varied at 20 hours or more to the very high band (2.0% to 3.5% and 3.0% to 5.6% of caregivers in each wave, respectively). |
| Caregiving intensity (LCA indicator) | Categorical variable combining hours and place of care at each of waves 2 to 13. Caregivers both inside and outside the household were grouped with caregivers inside the household, and high and very high hours outside the household were combined, because several categories included fewer than 5% of caregivers (Weller et al., 2020). Seven categories: low (0 to 9 hours), medium (10 to 19 hours) and high (20 or more hours) outside the household; low, medium, high (20 to 34 hours) and very high (35 or more hours) inside the household. Coded as missing at waves without caregiving, as no hours or place of care were recorded. |
| ***Outcomes*** | |
| Physical inactivity | Binary variable derived from the short-form IPAQ items on the number of days and the usual time per day spent on vigorous and on moderate physical activity (excluding walking) in the past 7 days. Participants were classified as physically active (=0) if they reported ≥75 minutes of vigorous activity, ≥150 minutes of moderate activity, or ≥150 minutes of moderate and vigorous activity combined per week, in line with the UK Chief Medical Officers' guidelines; otherwise as physically inactive (=1). |
| Fruit and vegetable consumption | Continuous variable measuring the average number of daily portions of fruit and vegetables, derived from the number of days in a usual week on which participants ate fruit and vegetables and the number of portions eaten on those days. |
| Problematic drinking | Binary variable derived from the three AUDIT-C items on the frequency of drinking, the number of drinks on a typical drinking day and the frequency of having 6 or more units (women) or 8 or more units (men) on a single occasion, each scored 0 to 4 (total 0 to 12). Problematic drinking (=1) was defined as a score ≥3 (women) or ≥4 (men); otherwise no problematic drinking (=0). |

| Variable | Definition |
| --- | --- |
| Current smoking | Binary variable based on whether participants smoked cigarettes, excluding electronic cigarettes. Current smoker (=1) or non-smoker (=0). |
| Outcome wave | Latest available wave with the outcome observed: wave 13, or wave 11, 9 or 7 for participants who left the study earlier. Included in adjusted models to account for period effects. |
| ***Health behaviours at baseline*** | |
| Baseline wave | Wave 2 for participants first observed as caregivers at waves 2 to 4, and wave 5 for participants first observed as caregivers at wave 5 or later. |
| Walking at baseline | Categorical proxy for physical activity at baseline, as the physical activity module in waves 2 and 5 covered walking only. Derived from the number of days in the past four weeks on which participants walked for 30 minutes or more: none; 1 to 2 days; 3 to 4 days; 5 to 6 days; every day. A sports-based alternative measure was not used because of 38% missingness. |
| Fruit and vegetable consumption at baseline | Categorical variable derived from the number of days in a usual week on which participants ate fruit and vegetables and the number of portions eaten on those days: 0 portions; 1 to 3 portions; 4 portions; 5 or more portions per day. |
| Alcohol consumption at baseline | Categorical proxy for problematic drinking at baseline, as the AUDIT-C was not administered in waves 2 and 5. Derived from items on whether participants had ever had an alcoholic drink and how often they had an alcoholic drink in the past 12 months: none; monthly but less than weekly; 1 to 4 per week; 5 or more per week. |
| Smoking at baseline | Categorical variable based on whether participants had ever smoked a cigarette, a cigar or a pipe and whether they smoked cigarettes at the baseline wave: never; former; current smoker. |
| ***Covariates (measured at baseline)*** | |
| Sex | Binary variable: men or women, based on the longitudinally consistent derived variable in the cross-wave file. |
| Age group | Age at baseline grouped into four lifecourse stages: early adulthood (16 to 29); early mid-adulthood (30 to 49); late mid-adulthood (50 to 64); late adulthood (65 and over). |
| Ethnicity | Categorical variable: White; Black; Indian; Pakistani or Bangladeshi; other Asian or other ethnicity. More detailed categories were not possible due to small numbers. |
| Highest qualification | Categorical variable: no qualification; GCSE, A-level or other qualification; degree or other higher qualification. |
| Occupational class | Categorical variable based on the three-class NS-SEC: managerial and professional; intermediate; routine occupations; with an additional category for participants not in employment. |
| Household income quintile | Net household income equivalised using the modified OECD scale and divided into quintiles. |
| Employment status | Categorical variable: full-time employed (30 or more hours per week); part-time employed; not in paid employment. |
| Number of children | Number of own children aged under 16 in the household, including natural, step and adopted children: 0; 1; 2; 3 or more. |

| Variable | Definition |
| --- | --- |
| Cohabiting status | Binary variable: married, in a civil partnership or living with a partner; single, separated, divorced or widowed. |
| Household size | Categorical variable: 1; 2; 3 to 4; 5 or more people. |
| Self-rated general health | Binary variable: excellent, very good or good (=0); fair or poor (=1). |
| GHQ-12 | Continuous variable (0 to 36) from the 12-item General Health Questionnaire measuring psychological distress. Higher scores indicate greater distress. |
| SF-12 PCS | Continuous variable (0 to 100) measuring physical health functioning, included in the models for physical inactivity only, because limitations in physical health directly affect the ability to be physically active. Higher scores indicate better functioning. |

### S2: Baseline health behaviours

**Table S.2:** Association between baseline health behaviour measures and the corresponding outcome at follow-up among UKHLS participants (n=8,556), showing unadjusted odds ratios from logistic regression or coefficients from linear regression, pooled from multiple imputation (m=10) and accounting for the complex survey design.

| Baseline measure | Estimate | 95% CI | p |
| --- | --- | --- | --- |
| ***Physical inactivity, days walking 30+ minutes (odds ratio)*** | | | <0.001 |
| None | 1.00 | - | |
| 1 to 2 days | 0.59 | (0.53, 0.66) | |
| 3 to 4 days | 0.52 | (0.45, 0.60) | |
| 5 to 6 days | 0.51 | (0.44, 0.60) | |
| Every day | 0.43 | (0.37, 0.49) | |
| ***Fruit and vegetables, portions per day (coefficient)*** | | | <0.001 |
| 0 | Ref. | - | |
| 1 to 3 | 2.0 | (1.5, 2.5) | |
| 4 | 3.1 | (2.6, 3.6) | |
| 5 or more | 4.1 | (3.6, 4.6) | |
| ***Problematic drinking, drinking frequency (odds ratio)*** | | | <0.001 |
| None | 1.00 | - | |
| Monthly, less than weekly | 4.40 | (3.38, 5.69) | |
| 1 to 4 per week | 25.84 | (20.01, 33.37) | |
| 5 or more per week | 91.84 | (67.76, 124.47) | |

| Baseline measure | Estimate | 95% CI | p |
|---|---|---|---|
| ***Current smoking, smoking status (odds ratio)*** | | | <0.001 |
| Never | 1.00 | - | |
| Former | 5.70 | (2.38, 8.44) | |
| Current | 234.58 | (162.27, 339.12) | |

Notes: Estimates are survey weighted and pooled across ten imputed datasets. Reference categories are shown with an estimate of 1.00 (odds ratios) or Ref. (coefficients). P-values are from Wald tests of the baseline measure. CI=confidence interval.

### S2: DAG

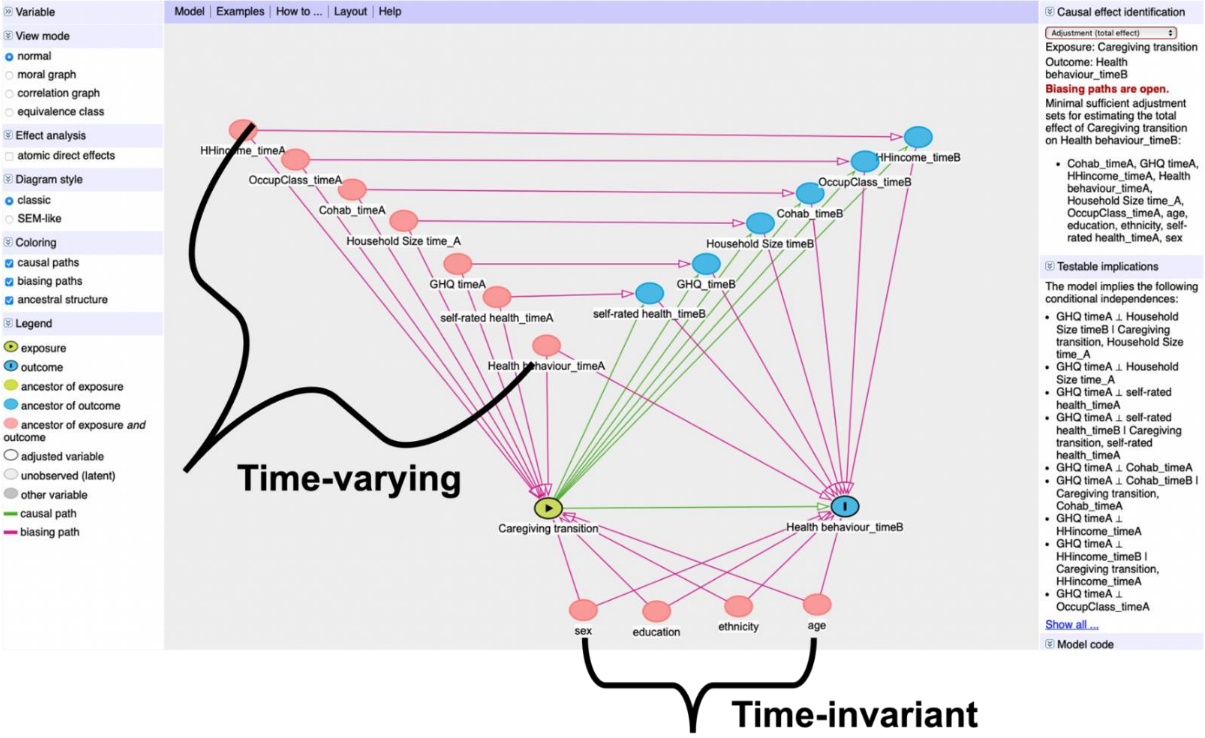


**Figure S.1:** Directed acyclic graph (DAG) illustrating the assumed relationships between caregiving intensity trajectories and health behaviours. Time-invariant characteristics and characteristics measured at or before baseline were adjusted for. Time-varying characteristics measured during or after the caregiving trajectory might lie on the causal pathway between caregiving and health behaviours and were therefore not adjusted for (dashed boxes and arrows). The DAG was created in DAGitty (Textor et al., 2016).

### S3: Sample size

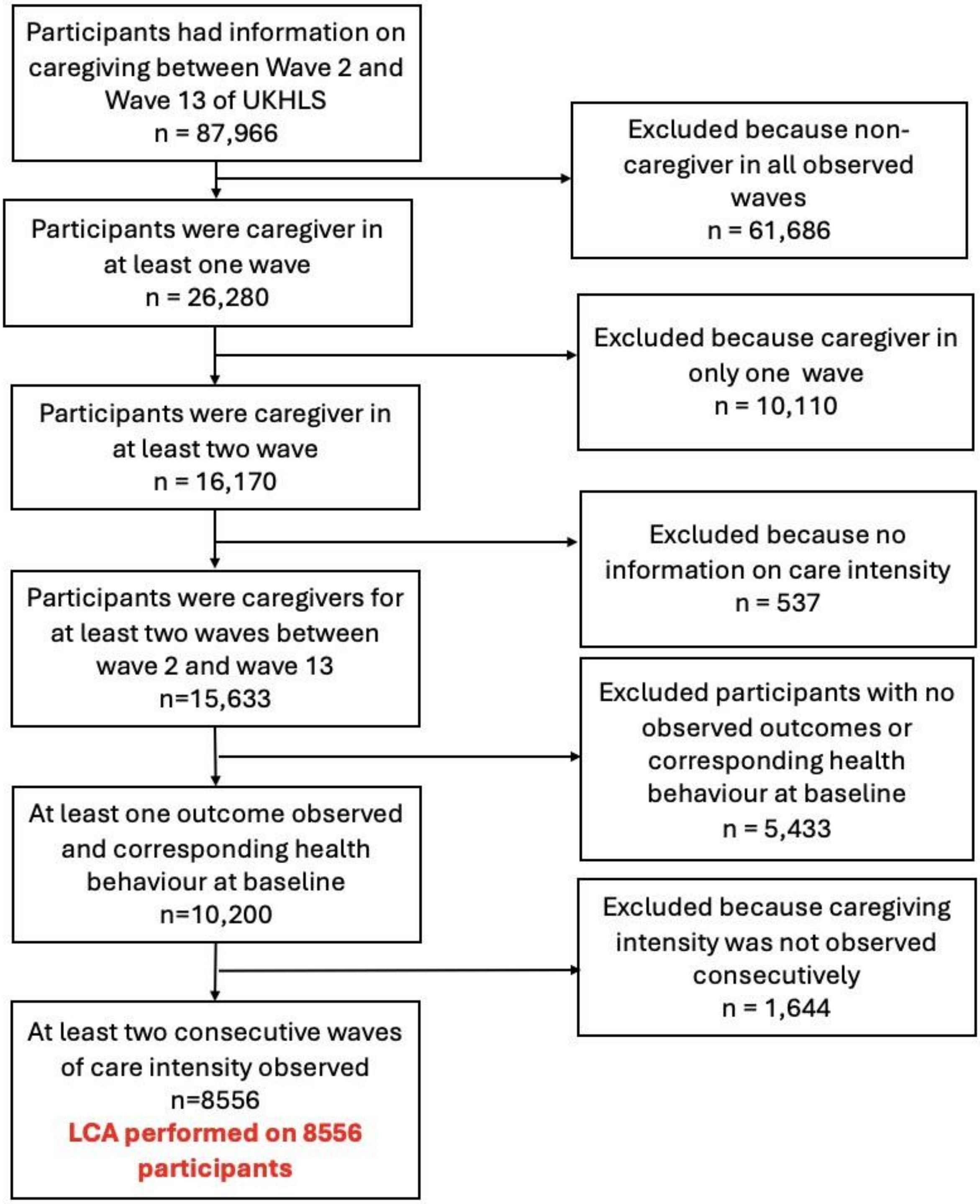


**Figure S.2:** Sample size flow chart for the latent class analysis of caregiving intensity across UKHLS waves 2 to 13. Of 87,966 participants with caregiving status observed, 26,280 provided care in at least one wave and 16,170 in at least two waves. After excluding participants with missing caregiving intensity (n=537), without baseline or outcome health behaviour data (n=5,433) and without caregiving intensity observed in at least two consecutive waves (n=1,644), the analytical sample comprised 8,556 participants.

**Table S.3:** Missing data by outcome among the 8,556 participants in the analytical sample, based on the sample size flow charts for each outcome.

| | Physical inactivity | Fruit and vegetables | Problematic drinking | Current smoking |
| --- | --- | --- | --- | --- |
| Outcome missing | 185 | 109 | 191 | 4 |
| Baseline measure missing | 8 | 16 | 764 | 1 |
| Outcome and baseline measure observed, n (%) | 8,363 (97.7) | 8,431 (98.5) | 7,601 (88.8) | 8,551 (99.9) |
| Of these, missing at least one covariate | 1,052 | 790 | 302 | 801 |
| Education | 22 | 23 | 20 | 23 |
| Ethnicity | 2 | 2 | 2 | 2 |
| Occupational class | 99 | 106 | 97 | 107 |
| Income quintile | 25 | 26 | 24 | 26 |
| Employment status | 7 | 5 | 6 | 7 |
| Cohabiting status | 5 | 5 | 3 | 5 |
| GHQ-12 | 638 | 587 | 161 | 653 |
| Self-rated health | 579 | 593 | 110 | 592 |
| SF-12 physical component summary | 882 | | | |
| **Complete cases, n (%)** | **7,311 (85.4)** | **7,641 (89.3)** | **7,299 (85.3)** | **7,750 (90.6)** |

Notes: Counts follow the sequence of the sample size flow charts for each outcome, so that participants with a missing outcome or baseline measure are not counted again in later rows. For problematic drinking, participants without drinking frequency at baseline were therefore removed before covariate missingness was counted. Counts for individual covariates are not mutually exclusive. After multiple imputation, all 8,556 participants were included in the analyses.

### S4: Missing data and multiple imputation

To account for item non-response, multiple imputation by chained equations was performed using the mice package in R (Van Buuren, 2018). Multiple imputation assumes that data are missing at random, meaning that the probability of data being missing is unrelated to the missing values themselves, conditional on the observed data.

The number of imputed datasets was determined using the two-stage approach proposed by Von Hippel (2020). A pilot analysis with 20 imputations was performed, the fraction of missing information was estimated for each model, and the number of required imputations was calculated with the R package howManyImputations (Von Hippel, 2020). For the models adjusted for selected covariates, this indicated that 2 to 5 imputations were required for a coefficient of variation of 0.10 and 4 to 17 imputations for a coefficient of variation of 0.05. Ten imputed datasets were therefore generated, which balanced precision with computational feasibility.

The outcomes were included in the imputation model, as this improves the prediction of missing covariates. There is no consensus on whether imputed outcomes should be retained in the analysis or deleted after imputation, but both approaches perform similarly when the outcome is included in the imputation model (Kontopantelis et al., 2017). Given the low proportion of missing outcomes (below 3%), imputed outcomes were retained in the analysis.

The random seed was set to 12345 to enable reproducibility, and the algorithm ran for 10 iterations. All variables in the substantive models were included in the imputation model. No additional auxiliary variables were identified, because the substantive models already contained the demographic and socioeconomic variables that are usually associated with missingness and with the outcomes. Imputation methods were specified to match the variable type. Ordinal logistic regression was used for education, income quintile, household size, number of children and the baseline measures of walking, fruit and vegetable consumption and drinking frequency. Binary logistic regression was used for the three binary outcomes, cohabiting status, sex and self-rated health. Multinomial logistic regression was used for latent class, ethnicity, occupational class, employment status and baseline smoking status. Predictive mean matching was used for age, GHQ-12, the SF-12 physical component summary and fruit and vegetable consumption at follow-up, to avoid implausible values. The imputed variables were inspected for plausibility, and estimates from the ten imputed datasets were pooled using Rubin's rules (Rubin, 1996).

Participants with incomplete data differed from those with complete data in latent class membership, the health behaviour outcomes, baseline health behaviours and most covariates, apart from sex and cohabiting status (Table S.4). A complete case analysis produced very similar estimates to the main analysis (Table S.5).

**Table S.4:** Characteristics of participants with complete and incomplete data among the 8,556 participants in the analytical sample. Row percentages are shown.

| Characteristic | Complete cases, n (%) | Incomplete cases, n (%) | p |
|---|---|---|---|
| Total | 6,803 (79.5) | 1,753 (20.5) | |
| *Latent class* | | | <0.001 |
| Low outside | 3,538 (83.5) | 697 (16.5) | |
| Mixed outside | 833 (77.3) | 245 (22.7) | |
| Low to medium inside | 1,145 (76.8) | 346 (23.2) | |
| High inside | 941 (71.4) | 377 (28.6) | |
| Increase | 346 (79.7) | 88 (20.3) | |
| *Physical inactivity* | | | <0.001 |
| Active | 3,126 (83.9) | 598 (16.1) | |
| Inactive | 3,677 (79.1) | 970 (20.9) | |
| Fruit and vegetables, portions/day, mean (SD) | 3.8 (2.2) | 3.4 (2.2) | <0.001 |
| *Current smoking* | | | <0.001 |
| No | 5,902 (80.3) | 1,445 (19.7) | |
| Yes | 901 (74.8) | 304 (25.2) | |
| *Problematic drinking* | | | <0.001 |
| No | 3,539 (78.4) | 974 (21.6) | |
| Yes | 3,264 (84.7) | 588 (15.3) | |
| *Days walking 30+ minutes (baseline)* | | | <0.001 |
| None | 1,753 (75.1) | 582 (24.9) | |
| 1 to 2 | 2,392 (80.6) | 577 (19.4) | |
| 3 to 4 | 931 (83.5) | 184 (16.5) | |
| 5 to 6 | 671 (82.5) | 142 (17.5) | |
| Every day | 1,056 (80.2) | 260 (19.8) | |
| *Fruit and vegetable portions per day (baseline)* | | | <0.001 |
| 0 | 51 (77.3) | 15 (22.7) | |
| 1 to 3 | 3,642 (78.0) | 1,030 (22.0) | |
| 4 | 1,316 (81.4) | 300 (18.6) | |
| 5 or more | 1,794 (82.1) | 391 (17.9) | |
| *Alcoholic drinks (baseline)* | | | <0.001 |
| None | 839 (79.9) | 211 (20.1) | |
| Monthly, less than weekly | 2,279 (87.7) | 319 (12.3) | |
| 1 to 4 per week | 2,728 (89.6) | 317 (10.4) | |
| 5 or more per week | 957 (90.0) | 106 (10.0) | |
| *Smoking status (baseline)* | | | <0.001 |
| Never | 3,000 (78.8) | 808 (21.2) | |
| Former | 2,627 (82.7) | 550 (17.3) | |
| Current | 1,176 (74.9) | 394 (25.1) | |
| *Sex* | | | 0.23 |
| Men | 2,529 (78.8) | 679 (21.2) | |
| Women | 4,274 (79.9) | 1,074 (20.1) | |
| *Age group* | | | <0.001 |
| 16 to 29 | 480 (75.5) | 156 (24.5) | |
| 30 to 49 | 2,295 (79.4) | 597 (20.6) | |
| 50 to 64 | 2,651 (81.7) | 593 (18.3) | |
| 65 and over | 1,377 (77.2) | 407 (22.8) | |

| Characteristic | Complete cases, n (%) | Incomplete cases, n (%) | p |
|---|---|---|---|
| Age, mean (SE) | 52.3 (0.17) | 52.1 (0.38) | 0.66 |
| *Cohabiting status* | | | 0.09 |
| Single, separated or widowed | 1,753 (78.3) | 485 (21.7) | |
| Married or cohabiting | 5,050 (80.0) | 1,263 (20.0) | |
| *Highest qualification* | | | <0.001 |
| No qualification | 762 (67.4) | 368 (32.6) | |
| GCSE, A-level or other | 3,544 (80.4) | 863 (19.6) | |
| Degree or higher | 2,497 (83.3) | 499 (16.7) | |
| *Occupational class* | | | <0.001 |
| Managerial and professional | 1,679 (86.1) | 271 (13.9) | |
| Intermediate | 934 (84.1) | 177 (15.9) | |
| Routine | 1,187 (80.1) | 294 (19.9) | |
| Not employed | 3,003 (76.9) | 903 (23.1) | |
| *Employment status* | | | [add p-value] |
| Full-time | 2,729 (81.7) | 613 (18.3) | |
| Part-time | 1,247 (82.8) | 259 (17.2) | |
| Not in paid employment | 2,827 (76.4) | 874 (23.6) | |
| *Income quintile* | | | <0.001 |
| 1 (lowest) | 1,082 (72.3) | 415 (27.7) | |
| 2 | 1,343 (77.1) | 398 (22.9) | |
| 3 | 1,389 (80.9) | 327 (19.1) | |
| 4 | 1,464 (82.4) | 313 (17.6) | |
| 5 (highest) | 1,525 (84.8) | 274 (15.2) | |
| *Household size* | | | <0.001 |
| 1 | 820 (80.5) | 199 (19.5) | |
| 2 | 2,827 (80.8) | 670 (19.2) | |
| 3 to 4 | 2,464 (79.8) | 625 (20.2) | |
| 5 or more | 692 (72.8) | 259 (27.2) | |
| *Children under 16 in household* | | | 0.001 |
| 0 | 5,060 (79.9) | 1,270 (20.1) | |
| 1 | 763 (81.2) | 177 (18.8) | |
| 2 | 682 (78.2) | 190 (21.8) | |
| 3 or more | 298 (72.0) | 116 (28.0) | |
| *Self-rated health* | | | <0.001 |
| Excellent, very good or good | 5,455 (86.4) | 857 (13.6) | |
| Fair or poor | 1,348 (81.6) | 303 (18.4) | |
| GHQ-12, mean (SE) | 11.6 (0.07) | 12.1 (0.18) | 0.002 |
| SF-12 physical component summary, mean (SE) | 49.5 (0.13) | 48.0 (0.39) | <0.001 |

Notes: Complete cases had no missing data on any analysis variable. P-values are from chi-squared tests for categorical variables and t-tests for continuous variables. SE=standard error.

### S5: Complete case analysis

**Table S.5:** Complete case analysis of the associations between latent class of caregiving intensity and health behaviours at follow-up among participants without missing data on any analysis variable, showing odds ratios from logistic regression and coefficients from linear regression and accounting for the complex survey design. Results are shown for Model 1 (unadjusted), Model 2 (adjusted for the corresponding health behaviour at baseline) and Model 3 (additionally adjusted for selected covariates).

| | **Model 1** | | **Model 2** | | **Model 3** | |
|---|---|---|---|---|---|---|
| **Latent class** | **Est.** | **95% CI** | **Est.** | **95% CI** | **Est.** | **95% CI** |
| ***Physical inactivity, odds ratios (n=7,311)*** | | | | | | |
| Low outside | 1.00 | - | 1.00 | - | 1.00 | - |
| Mixed outside | 1.20 | (1.02, 1.41) | 1.17 | (0.99, 1.38) | 0.98 | (0.83, 1.16) |
| Low to medium inside | 1.47 | (1.27, 1.71) | 1.41 | (1.21, 1.64) | 1.34 | (1.13, 1.58) |
| High inside | 1.99 | (1.69, 2.35) | 1.87 | (1.59, 2.20) | 1.52 | (1.27, 1.82) |
| Increase | 1.22 | (0.96, 1.56) | 1.20 | (0.94, 1.53) | 1.09 | (0.85, 1.41) |
| ***Problematic drinking, odds ratios (n=7,299)*** | | | | | | |
| Low outside | 1.00 | - | 1.00 | - | 1.00 | - |
| Mixed outside | 0.71 | (0.60, 0.83) | 0.84 | (0.69, 1.02) | 0.85 | (0.70, 1.04) |
| Low to medium inside | 0.58 | (0.50, 0.68) | 0.68 | (0.56, 0.81) | 0.75 | (0.61, 0.91) |
| High inside | 0.52 | (0.45, 0.62) | 0.70 | (0.57, 0.86) | 0.77 | (0.61, 0.96) |
| Increase | 0.60 | (0.48, 0.76) | 0.70 | (0.52, 0.93) | 0.80 | (0.58, 1.09) |
| ***Current smoking, odds ratios (n=7,750)*** | | | | | | |
| Low outside | 1.00 | - | 1.00 | - | 1.00 | - |
| Mixed outside | 1.73 | (1.38, 2.18) | 1.27 | (0.92, 1.75) | 1.20 | (0.85, 1.70) |
| Low to medium inside | 1.73 | (1.40, 2.13) | 1.85 | (1.36, 2.52) | 1.91 | (1.37, 2.67) |
| High inside | 2.23 | (1.81, 2.76) | 1.51 | (1.12, 2.05) | 1.63 | (1.15, 2.32) |
| Increase | 1.31 | (0.92, 1.87) | 0.95 | (0.58, 1.53) | 1.16 | (0.68, 1.98) |
| ***Fruit and vegetables, portions per day, coefficients (n=7,641)*** | | | | | | |
| Low outside | Ref. | - | Ref. | - | Ref. | - |
| Mixed outside | -0.1 | (-0.2, 0.1) | 0.0 | (-0.2, 0.2) | 0.1 | (-0.1, 0.2) |
| Low to medium inside | -0.6 | (-0.7, -0.4) | -0.4 | (-0.6, -0.3) | -0.3 | (-0.4, -0.1) |
| High inside | -0.7 | (-0.8, -0.5) | -0.4 | (-0.6, -0.3) | -0.3 | (-0.4, -0.1) |
| Increase | -0.3 | (-0.6, 0.0) | -0.2 | (-0.5, 0.0) | -0.2 | (-0.4, 0.1) |

Notes: Est.=odds ratio for physical inactivity, problematic drinking and current smoking, and coefficient in portions per day for fruit and vegetable consumption. CI=confidence interval.

### S6: Sequence analysis plots

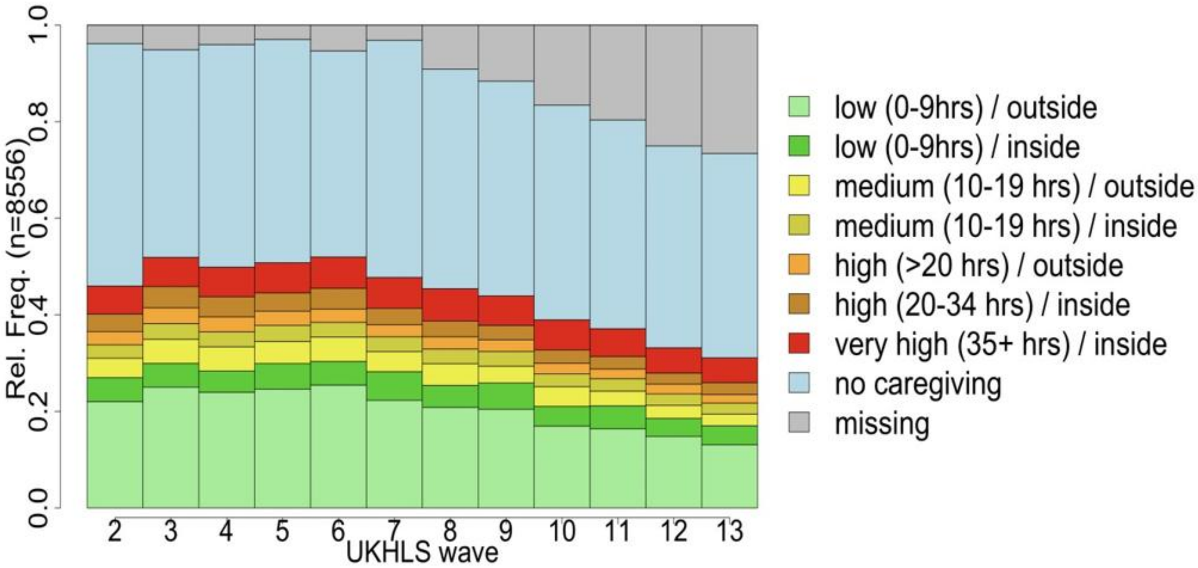


**Figure S.3:** State distribution plot of caregiving intensity across UKHLS waves 2 to 13 for the whole analytical sample (n=8,556). States combine weekly hours of care with the place of care. "No caregiving" indicates waves at which a participant did not provide care and "missing" indicates waves without caregiving information. Plots were produced with the TraMineR package (Gabadinho et al., 2024) (Gabadinho et al., 2024).

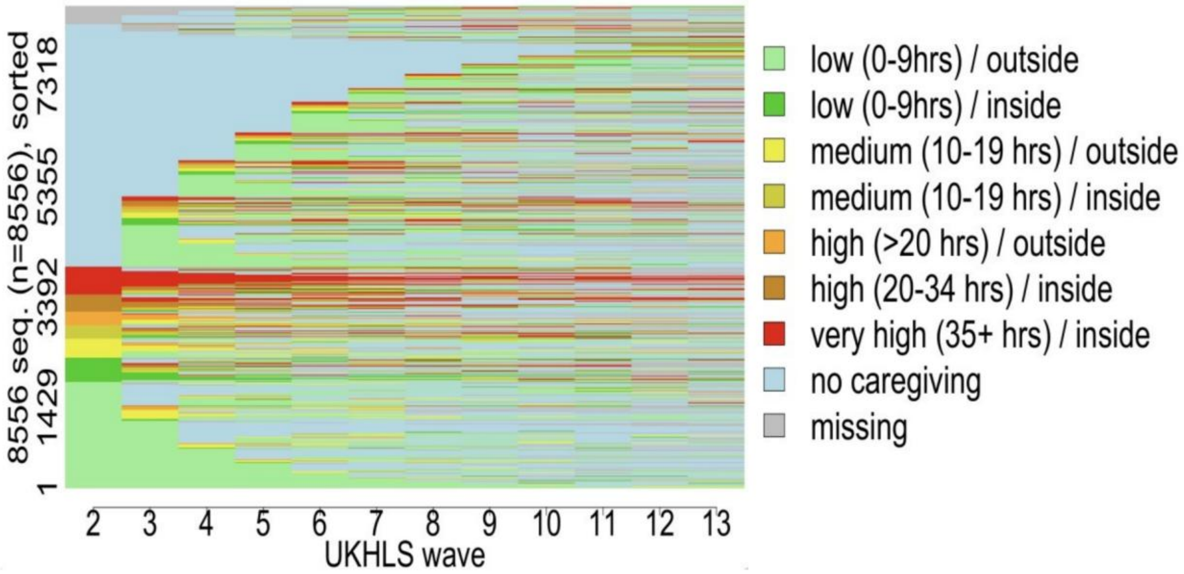


**Figure S.4:** Sequence index plot of caregiving intensity across UKHLS waves 2 to 13 for the whole analytical sample (n=8,556). Each row represents one participant, and sequences are sorted by the state at the start of observation.

### S7: Fit statistics

**Table S.6** Matrix of average posterior probabilities for the five-class latent class solution (n=8,556). Values represent the average probability of participants classified into each latent class (rows) being assigned to each possible class (columns). High diagonal values and low off-diagonal values indicate good classification quality.

| | [1] | [2] | [3] | [4] | [5] |
|---|---|---|---|---|---|
| [1] | **0.91** | 0.00 | 0.06 | 0.02 | 0.00 |
| [2] | 0.00 | **0.92** | 0.00 | 0.03 | 0.04 |
| [3] | 0.06 | 0.91 | **0.89** | 0.04 | 0.00 |
| [4] | 0.03 | 0.06 | 0.06 | **0.82** | 0.03 |
| [5] | 0.00 | 0.08 | 0.00 | 0.04 | **0.87** |

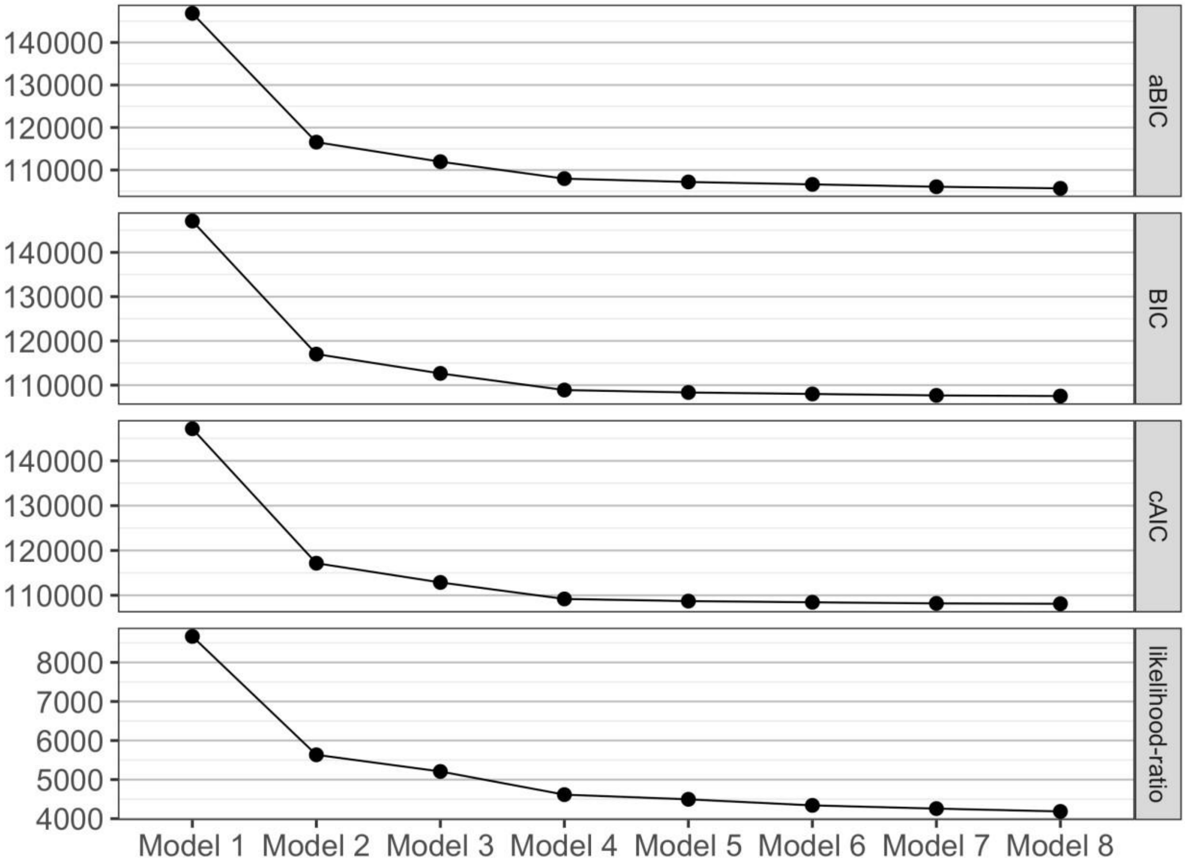


**Figure S.5:** Elbow plot of model fit statistics (BIC, aBIC and cAIC) for latent class models of caregiving intensity with one to eight classes across UKHLS waves 2 to 13 (n=8,556).

### S8: Posterior probabilities

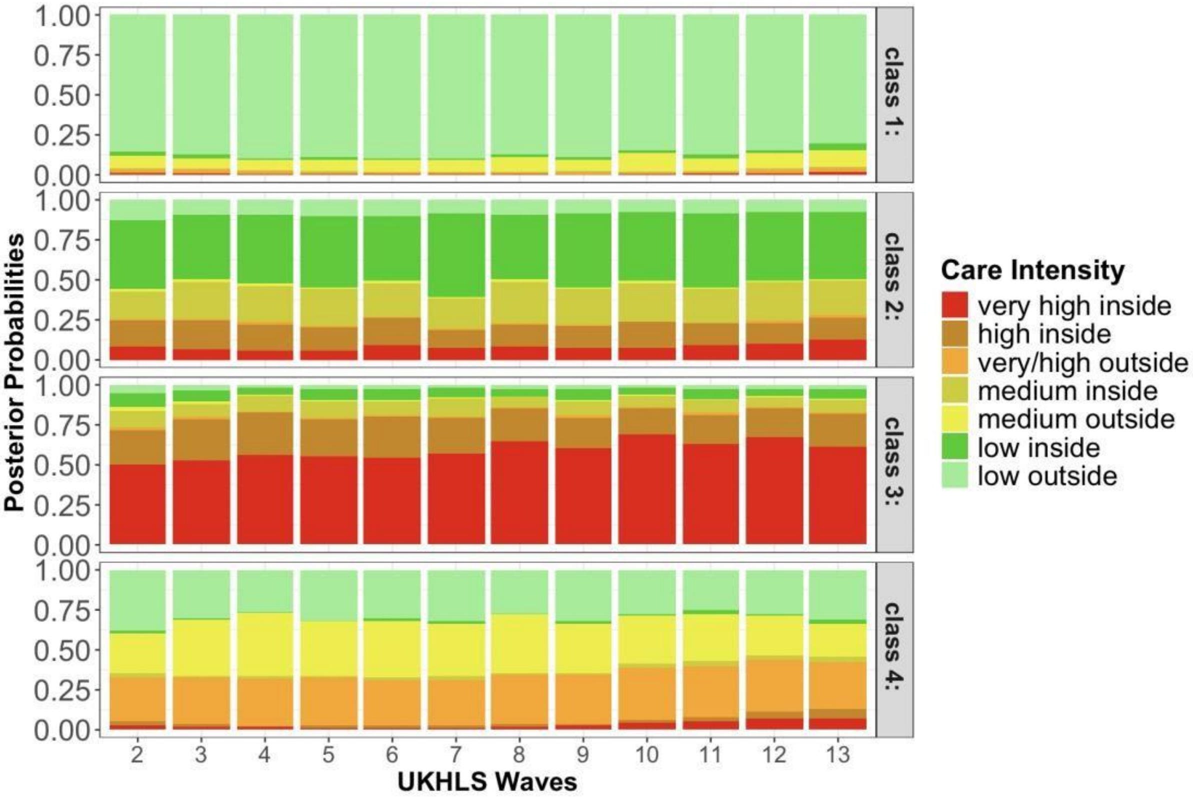



**Figure S.6:** Posterior probability plot of the four-class solution of caregiving intensity trajectories across UKHLS waves 2 to 13 (n=8,556). Each panel represents a latent class and shows the distribution of caregiving intensity states at each wave.

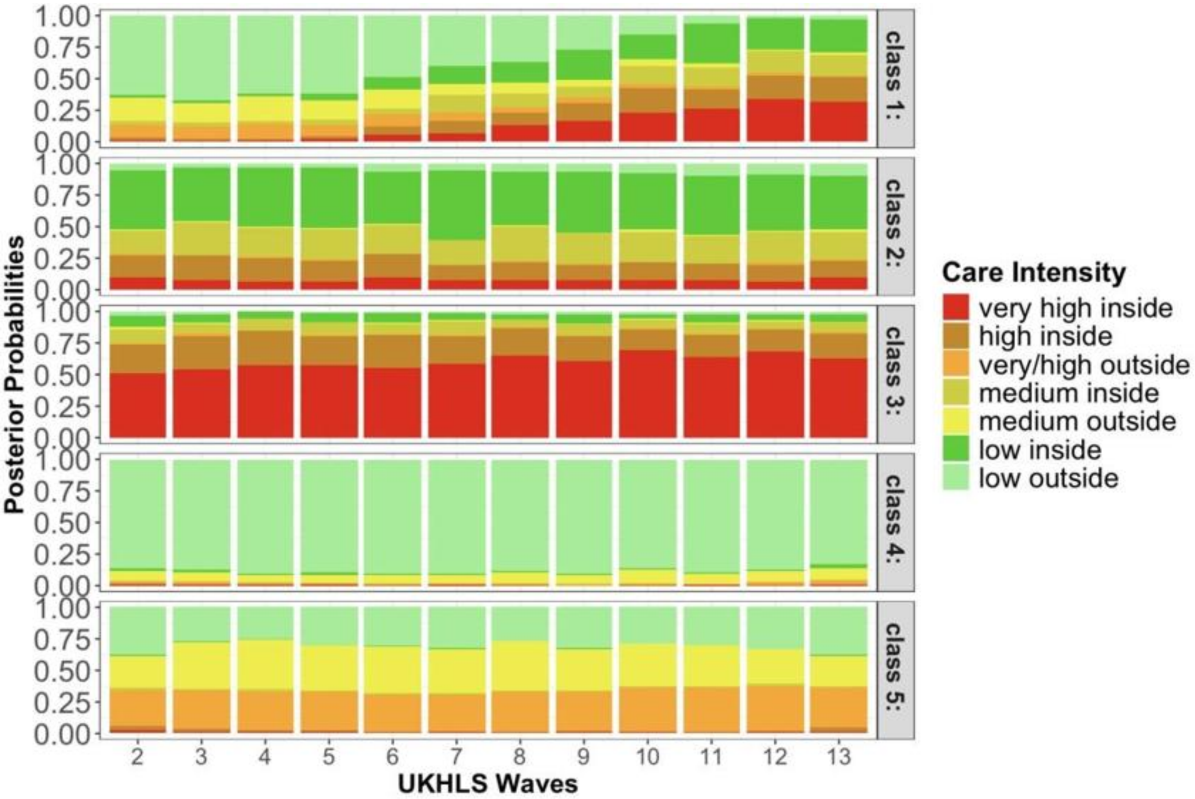


**Figure S.7:** Posterior probability plot of the selected five-class solution of caregiving intensity trajectories across UKHLS waves 2 to 13 (n=8,556). Class 1 is Increase, class 2 Low to medium inside, class 3 High inside, class 4 Low outside and class 5 Mixed outside (Supplement 8).

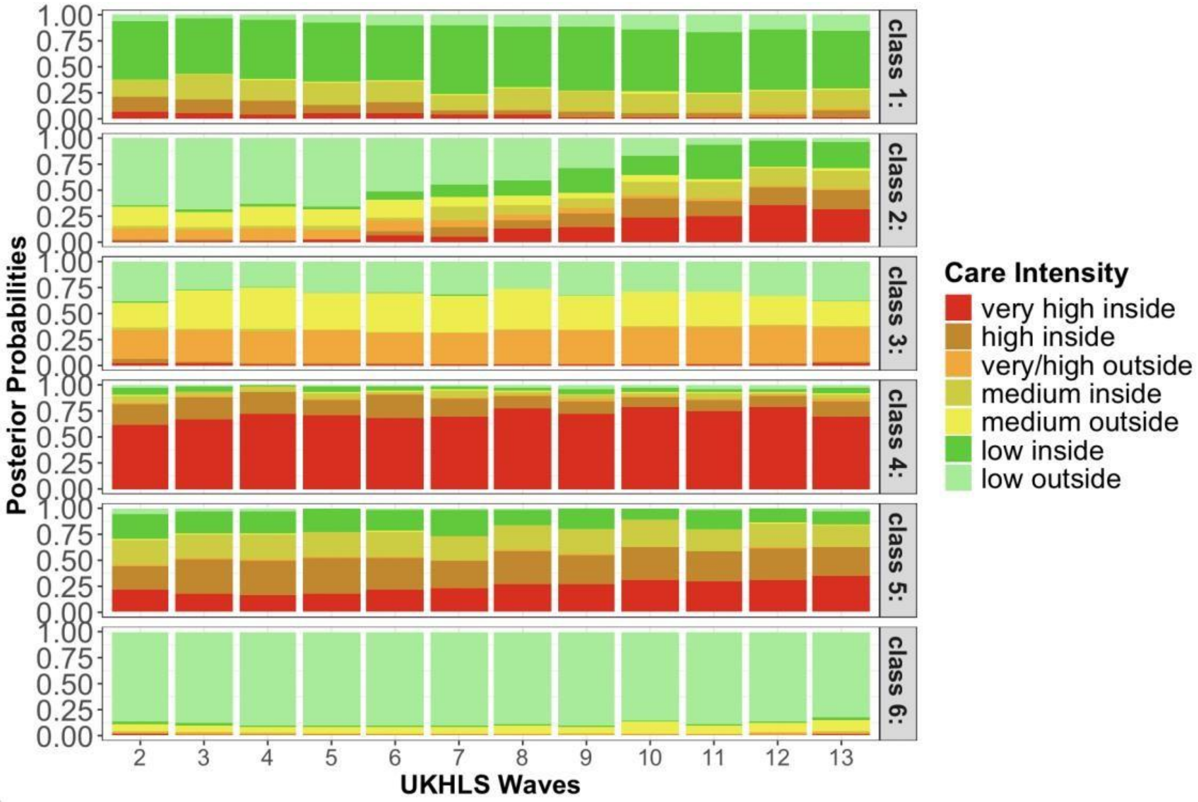


**Figure S.8:** Posterior probability plot of the six-class solution of caregiving intensity trajectories across UKHLS waves 2 to 13 (n=8,556). Compared with the five-class solution, the six-class solution added a further stable class.

**Table S.7:** Matrix of average posterior probabilities of class membership for the five-class solution (n=8,556). Rows show participants assigned to each class and columns their average posterior probability of belonging to each class.

| Assigned class | Increase | Low to medium inside | High inside | Low outside | Mixed outside |
| --- | --- | --- | --- | --- | --- |
| Increase | **0.91** | 0.00 | 0.06 | 0.02 | 0.00 |
| Low to medium inside | 0.00 | **0.92** | 0.00 | 0.03 | 0.04 |
| High inside | 0.06 | 0.01 | **0.89** | 0.04 | 0.00 |
| Low outside | 0.03 | 0.06 | 0.06 | **0.82** | 0.03 |
| Mixed outside | 0.00 | 0.08 | 0.00 | 0.04 | **0.87** |

Notes: Diagonal values (bold) closer to 1 and off-diagonal values closer to 0 indicate better classification, with diagonal values of 0.80 or above considered acceptable. Classes are listed in the order estimated by poLCA (1 to 5).

### S9: Class definitions

**Table S.8:** Labels and definitions of the latent classes of caregiving intensity across UKHLS waves 2 to 13 (n=8,556). Classes are numbered in the order estimated by poLCA. The Low outside class was the reference category in all regression models.

| Class | Label | n | % | Definition |
|---|---|---|---|---|
| 1 | Increase | 434 | 5.0 | Low hours of care outside the household at the start of observation, moving to high or very high hours inside the household, with the modal state changing from around wave 10. |
| 2 | Low to medium inside | 1,491 | 17.8 | Mainly low to medium hours of care (0 to 19 hours per week) inside the household, with occasional movements between hours. |
| 3 | High inside | 1,318 | 15.1 | Mainly high or very high hours of care (20 or more hours per week) inside the household. |
| 4 | Low outside | 4,235 | 50.8 | Mainly low hours of care (0 to 9 hours per week) outside the household, with few transitions. |
| 5 | Mixed outside | 1,078 | 11.4 | Care outside the household with a mix of low, medium and high hours and some movement between them. |

### S10: Full result tables

**Table S.9:** Regression results for physical inactivity; logistic regression models predicting physical inactivity across latent classes of caregiving intensity among UKHLS participants (n=8,556), showing pooled odds ratios from multiple imputation (m=10) and accounting for the complex survey design. Results are shown for Model 1 (unadjusted), Model 2 (adjusted for walking at baseline) and Model 3 (additionally adjusted for selected covariates).

| | | Model 1 | | Model 2 | | Model 3 | |
|---|---|---|---|---|---|---|---|
| | **Physical inactivity** | **Odds ratio** | **95% CI** | **Odds ratio** | **95% CI** | **Odds ratio** | **95% CI** |
| Latent class | Low outside | 1.00 | - | 1.00 | - | 1.00 | - |
| | Mixed outside | 1.21 | (1.03, 1.42) | 1.18 | (1.01, 1.38) | 0.98 | (0.83, 1.15) |
| | Low to medium inside | 1.46 | (1.26, 1.68) | 1.39 | (1.20, 1.61) | 1.32 | (1.12, 1.55) |
| | High inside | 1.98 | (1.70, 2.32) | 1.84 | (1.58, 2.16) | 1.48 | (1.24, 1.77) |
| | Increase | 1.21 | (0.96, 1.53) | 1.20 | (0.95, 1.51) | 1.11 | (0.87, 1.42) |
| Walking at baseline (days) | None | | | 1.00 | - | 1.00 | - |
| | 1 to 2 | | | 0.67 | (0.58, 0.76) | 0.82 | (0.71, 0.94) |
| | 3 to 4 | | | 0.59 | (0.49, 0.70) | 0.72 | (0.60, 0.86) |
| | 5 to 6 | | | 0.57 | (0.47, 0.68) | 0.69 | (0.57, 0.85) |
| | Every day | | | 0.48 | (0.41, 0.56) | 0.57 | (0.48, 0.68) |
| Age group | 16 to 29 | | | | | 1.00 | - |
| | 30 to 49 | | | | | 0.94 | (0.74, 1.20) |
| | 50 to 64 | | | | | 1.10 | (0.86, 1.40) |
| | 65 and over | | | | | 1.43 | (1.08, 1.88) |
| Sex | Men | | | | | 1.00 | - |
| | Women | | | | | 1.57 | (1.40, 1.76) |
| Highest qualification | No qualification | | | | | 1.00 | - |
| | GCSE, A-level or other | | | | | 0.82 | (0.68, 0.98) |
| | Degree or higher | | | | | 0.68 | (0.56, 0.83) |
| Ethnicity | White | | | | | 1.00 | - |
| | Black | | | | | 1.15 | (0.77, 1.73) |
| | Indian | | | | | 1.25 | (0.81, 1.92) |
| | Pakistani or Bangladeshi | | | | | 1.20 | (0.81, 1.79) |
| | Other Asian or other | | | | | 0.87 | (0.53, 1.41) |
| Occupational class | Not employed | | | | | 1.00 | - |
| | Managerial and professional | | | | | 1.11 | (0.77, 1.60) |
| | Intermediate | | | | | 0.99 | (0.68, 1.44) |
| | Routine | | | | | 0.99 | (0.69, 1.42) |
| Income quintile | 1, lowest | | | | | 1.00 | - |
| | 2 | | | | | 0.92 | (0.77, 1.10) |
| | 3 | | | | | 0.99 | (0.83, 1.20) |
| | 4 | | | | | 0.90 | (0.74, 1.09) |
| | 5, highest | | | | | 0.81 | (0.67, 0.99) |
| Employment status | Not in paid employment | | | | | 1.00 | - |
| | Full-time | | | | | 0.96 | (0.67, 1.39) |
| | Part-time | | | | | 0.86 | (0.60, 1.23) |
| Children under 16 | 0 | | | | | 1.00 | - |
| | 1 | | | | | 0.97 | (0.80, 1.18) |
| | 2 | | | | | 0.90 | (0.73, 1.12) |
| | 3 or more | | | | | 1.03 | (0.74, 1.45) |

| | | Model 1 | | Model 2 | | Model 3 | |
|---|---|---|---|---|---|---|---|
| | **Physical inactivity** | **Odds ratio** | **95% CI** | **Odds ratio** | **95% CI** | **Odds ratio** | **95% CI** |
| Cohabiting status | Single, separated or widowed | | | | | 1.00 | - |
| | Married or cohabiting | | | | | 0.93 | (0.78, 1.10) |
| Household size | 1 | | | | | 1.00 | - |
| | 2 | | | | | 0.94 | (0.75, 1.19) |
| | 3 to 4 | | | | | 0.92 | (0.71, 1.20) |
| | 5 or more | | | | | 0.86 | (0.61, 1.20) |
| GHQ-12 score | per point | | | | | 1.01 | (1.00, 1.02) |
| Self-rated health | Excellent, very good or good | | | | | 1.00 | - |
| | Fair or poor | | | | | 1.15 | (0.96, 1.38) |
| SF-12 PCS | per point | | | | | 0.98 | (0.97, 0.98) |
| Outcome wave | Wave 7 | | | | | 1.00 | - |
| | Wave 9 | | | | | 0.83 | (0.70, 0.98) |
| | Wave 11 | | | | | 0.84 | (0.72, 0.99) |
| | Wave 13 | | | | | 0.91 | (0.80, 1.04) |

Notes: CI=confidence interval; GHQ-12=12-item General Health Questionnaire; SF-12 PCS=12-item Short Form Survey Physical Component Summary. Blank cells indicate variables that were not included in the model.

**Table S.10:** Regression results for problematic drinking; logistic regression models predicting problematic drinking across latent classes of caregiving intensity among UKHLS participants (n=8,556), showing pooled odds ratios from multiple imputation (m=10) and accounting for the complex survey design. Results are shown for Model 1 (unadjusted), Model 2 (adjusted for drinking frequency at baseline) and Model 3 (additionally adjusted for selected covariates).

| | | Model 1 | | Model 2 | | Model 3 | |
|---|---|---|---|---|---|---|---|
| | **Problematic drinking** | **Odds ratio** | **95% CI** | **Odds ratio** | **95% CI** | **Odds ratio** | **95% CI** |
| Latent class | Low outside | 1.00 | - | 1.00 | - | 1.00 | - |
| | Mixed outside | 0.69 | (0.59, 0.81) | 0.84 | (0.70, 1.01) | 0.86 | (0.71, 1.04) |
| | Low to medium inside | 0.55 | (0.47, 0.63) | 0.63 | (0.53, 0.75) | 0.71 | (0.59, 0.85) |
| | High inside | 0.49 | (0.42, 0.57) | 0.66 | (0.54, 0.80) | 0.75 | (0.61, 0.93) |
| | Increase | 0.60 | (0.48, 0.75) | 0.69 | (0.53, 0.91) | 0.77 | (0.57, 1.04) |
| Drinking frequency at baseline | None | | | 1.00 | - | 1.00 | - |
| | Monthly, less than weekly | | | 3.59 | (2.68, 4.81) | 2.91 | (2.12, 4.01) |
| | 1 to 4 per week | | | 20.50 | (15.38, 27.32) | 21.20 | (15.37, 29.24) |
| | 5 or more per week | | | 64.65 | (46.12, 90.61) | 89.37 | (60.94, 131.07) |
| Age group | 16 to 29 | | | | | 1.00 | - |
| | 30 to 49 | | | | | 0.56 | (0.42, 0.76) |
| | 50 to 64 | | | | | 0.42 | (0.31, 0.58) |
| | 65 and over | | | | | 0.21 | (0.15, 0.30) |
| Sex | Men | | | | | 1.00 | - |
| | Women | | | | | 1.69 | (1.48, 1.94) |
| Highest qualification | No qualification | | | | | 1.00 | - |
| | GCSE, A-level or other | | | | | 0.99 | (0.79, 1.23) |
| | Degree or higher | | | | | 0.83 | (0.66, 1.06) |
| Ethnicity | White | | | | | 1.00 | - |
| | Black | | | | | 0.76 | (0.48, 1.20) |
| | Indian | | | | | 0.50 | (0.27, 0.93) |

| | | Model 1 | | Model 2 | | Model 3 | |
|---|---|---|---|---|---|---|---|
| | **Problematic drinking** | **Odds ratio** | **95% CI** | **Odds ratio** | **95% CI** | **Odds ratio** | **95% CI** |
| | Pakistani or Bangladeshi | | | | | 0.27 | (0.10, 0.75) |
| | Other Asian or other | | | | | 0.56 | (0.27, 1.13) |
| Occupational class | Not employed | | | | | 1.00 | - |
| | Managerial and professional | | | | | 1.10 | (0.72, 1.69) |
| | Intermediate | | | | | 0.92 | (0.60, 1.42) |
| | Routine | | | | | 0.87 | (0.57, 1.34) |
| Income quintile | 1, lowest | | | | | 1.00 | - |
| | 2 | | | | | 1.14 | (0.91, 1.42) |
| | 3 | | | | | 1.12 | (0.90, 1.41) |
| | 4 | | | | | 1.41 | (1.12, 1.77) |
| | 5, highest | | | | | 1.26 | (1.00, 1.60) |
| Employment status | Not in paid employment | | | | | 1.00 | - |
| | Full-time | | | | | 1.13 | (0.73, 1.73) |
| | Part-time | | | | | 1.11 | (0.73, 1.69) |
| Children under 16 | 0 | | | | | 1.00 | - |
| | 1 | | | | | 1.26 | (1.00, 1.57) |
| | 2 | | | | | 1.18 | (0.91, 1.52) |
| | 3 or more | | | | | 0.99 | (0.63, 1.55) |
| Cohabiting status | Single, separated or widowed | | | | | 1.00 | - |
| | Married or cohabiting | | | | | 1.20 | (0.97, 1.49) |
| Household size | 1 | | | | | 1.00 | - |
| | 2 | | | | | 0.94 | (0.71, 1.24) |
| | 3 to 4 | | | | | 0.90 | (0.66, 1.22) |
| | 5 or more | | | | | 0.93 | (0.61, 1.40) |
| GHQ-12 score | per point | | | | | 1.00 | (0.99, 1.02) |
| Self-rated health | Excellent, very good or good | | | | | 1.00 | - |
| | Fair or poor | | | | | 0.79 | (0.65, 0.94) |
| Outcome wave | Wave 7 | | | | | 1.00 | - |
| | Wave 9 | | | | | 1.17 | (0.96, 1.43) |
| | Wave 11 | | | | | 0.81 | (0.67, 0.98) |
| | Wave 13 | | | | | 0.77 | (0.66, 0.90) |

Notes: As for Table S.9.

**Table S.11:** Regression results for current smoking; logistic regression models predicting current smoking across latent classes of caregiving intensity among UKHLS participants (n=8,556), showing pooled odds ratios from multiple imputation (m=10) and accounting for the complex survey design. Results are shown for Model 1 (unadjusted), Model 2 (adjusted for smoking status at baseline) and Model 3 (additionally adjusted for selected covariates).

| | | Model 1 | | Model 2 | | Model 3 | |
|---|---|---|---|---|---|---|---|
| | **Current smoking** | **Odds ratio** | **95% CI** | **Odds ratio** | **95% CI** | **Odds ratio** | **95% CI** |
| Latent class | Low outside | 1.00 | - | 1.00 | - | 1.00 | - |
| | Mixed outside | 1.78 | (1.43, 2.21) | 1.28 | (0.95, 1.74) | 1.19 | (0.86, 1.65) |
| | Low to medium inside | 1.61 | (1.31, 1.97) | 1.70 | (1.25, 2.29) | 1.75 | (1.26, 2.42) |
| | High inside | 2.23 | (1.82, 2.72) | 1.50 | (1.13, 2.00) | 1.58 | (1.14, 2.19) |
| | Increase | 1.21 | (0.86, 1.71) | 0.80 | (0.50, 1.26) | 0.90 | (0.54, 1.51) |
| Smoking at baseline | Never | | | 1.00 | - | 1.00 | - |
| | Former | | | 5.26 | (3.25, 8.51) | 6.42 | (4.01, 10.26) |

| | | **Model 1** | | **Model 2** | | **Model 3** | |
|---|---|---|---|---|---|---|---|
| | **Current smoking** | **Odds ratio** | **95% CI** | **Odds ratio** | **95% CI** | **Odds ratio** | **95% CI** |
| | Current | | | 235.54 | (149.68, 370.66) | 247.75 | (158.75, 386.66) |
| Age group | 16 to 29 | | | | | 1.00 | - |
| | 30 to 49 | | | | | 0.84 | (0.54, 1.30) |
| | 50 to 64 | | | | | 0.51 | (0.32, 0.79) |
| | 65 and over | | | | | 0.30 | (0.18, 0.51) |
| Sex | Men | | | | | 1.00 | - |
| | Women | | | | | 1.22 | (0.96, 1.54) |
| Highest qualification | No qualification | | | | | 1.00 | - |
| | GCSE, A-level or other | | | | | 0.80 | (0.59, 1.08) |
| | Degree or higher | | | | | 0.66 | (0.47, 0.95) |
| Ethnicity | White | | | | | 1.00 | - |
| | Black | | | | | 0.80 | (0.33, 1.99) |
| | Indian | | | | | 0.57 | (0.21, 1.54) |
| | Pakistani or Bangladeshi | | | | | 1.09 | (0.42, 2.78) |
| | Other Asian or other | | | | | 2.18 | (0.70, 6.86) |
| Occupational class | Not employed | | | | | 1.00 | - |
| | Managerial and professional | | | | | 1.39 | (0.63, 3.04) |
| | Intermediate | | | | | 1.23 | (0.55, 2.74) |
| | Routine | | | | | 1.83 | (0.85, 3.94) |
| Income quintile | 1, lowest | | | | | 1.00 | - |
| | 2 | | | | | 0.98 | (0.71, 1.35) |
| | 3 | | | | | 0.77 | (0.55, 1.07) |
| | 4 | | | | | 1.09 | (0.76, 1.55) |
| | 5, highest | | | | | 0.68 | (0.44, 1.06) |
| Employment status | Not in paid employment | | | | | 1.00 | - |
| | Full-time | | | | | 0.68 | (0.32, 1.47) |
| | Part-time | | | | | 0.82 | (0.38, 1.79) |
| Children under 16 | 0 | | | | | 1.00 | - |
| | 1 | | | | | 0.96 | (0.64, 1.43) |
| | 2 | | | | | 0.59 | (0.38, 0.89) |
| | 3 or more | | | | | 0.38 | (0.19, 0.79) |
| Cohabiting status | Single, separated or widowed | | | | | 1.00 | - |
| | Married or cohabiting | | | | | 0.78 | (0.57, 1.07) |
| Household size | 1 | | | | | 1.00 | - |
| | 2 | | | | | 0.70 | (0.46, 1.05) |
| | 3 to 4 | | | | | 0.76 | (0.47, 1.21) |
| | 5 or more | | | | | 1.49 | (0.74, 2.98) |
| GHQ-12 score | per point | | | | | 0.99 | (0.97, 1.01) |
| Self-rated health | Excellent, very good or good | | | | | 1.00 | - |
| | Fair or poor | | | | | 1.62 | (1.25, 2.11) |
| Outcome wave | Wave 7 | | | | | 1.00 | - |
| | Wave 9 | | | | | 0.94 | (0.68, 1.29) |
| | Wave 11 | | | | | 0.77 | (0.56, 1.05) |
| | Wave 13 | | | | | 0.42 | (0.32, 0.56) |

Notes: As for Table S.9.

**Table S.12:** Regression results for fruit and vegetable consumption; linear regression models predicting the average number of daily portions of fruit and vegetables across latent classes of caregiving intensity among UKHLS participants (n=8,556), showing pooled coefficients from multiple imputation (m=10) and accounting for the complex survey design. Results are shown for Model 1 (unadjusted), Model 2 (adjusted for fruit and vegetable consumption at baseline) and Model 3 (additionally adjusted for selected covariates).

| | | **Model 1** | | **Model 2** | | **Model 3** | |
|---|---|---|---|---|---|---|---|
| | **Fruit and vegetables** | **Coeff.** | **95% CI** | **Coeff.** | **95% CI** | **Coeff.** | **95% CI** |
| Latent class | Low outside | Ref. | - | Ref. | - | Ref. | - |
| | Mixed outside | -0.1 | (-0.3, 0.0) | -0.1 | (-0.2, 0.1) | 0.0 | (-0.1, 0.2) |
| | Low to medium inside | -0.6 | (-0.7, -0.5) | -0.4 | (-0.6, -0.3) | -0.3 | (-0.4, -0.1) |
| | High inside | -0.7 | (-0.9, -0.5) | -0.5 | (-0.6, -0.3) | -0.3 | (-0.4, -0.1) |
| | Increase | -0.2 | (-0.5, 0.0) | -0.2 | (-0.4, 0.1) | -0.1 | (-0.4, 0.1) |
| Fruit and vegetables at baseline (portions) | 0 | | | Ref. | - | Ref. | - |
| | 1 to 3 | | | 2.0 | (1.7, 2.3) | 1.7 | (1.4, 2.0) |
| | 4 | | | 3.1 | (2.8, 3.5) | 2.7 | (2.3, 3.0) |
| | 5 or more | | | 4.1 | (3.7, 4.4) | 3.5 | (3.2, 3.9) |
| Age group | 16 to 29 | | | | | Ref. | - |
| | 30 to 49 | | | | | 0.0 | (-0.2, 0.2) |
| | 50 to 64 | | | | | 0.3 | (0.1, 0.5) |
| | 65 and over | | | | | 0.3 | (0.0, 0.5) |
| Sex | Men | | | | | Ref. | - |
| | Women | | | | | 0.2 | (0.1, 0.3) |
| Highest qualification | No qualification | | | | | Ref. | - |
| | GCSE, A-level or other | | | | | 0.2 | (0.1, 0.4) |
| | Degree or higher | | | | | 0.6 | (0.4, 0.8) |
| Ethnicity | White | | | | | Ref. | - |
| | Black | | | | | 0.1 | (-0.3, 0.4) |
| | Indian | | | | | 0.1 | (-0.3, 0.6) |
| | Pakistani or Bangladeshi | | | | | -0.2 | (-0.6, 0.2) |
| | Other Asian or other | | | | | 0.1 | (-0.4, 0.5) |
| Occupational class | Not employed | | | | | Ref. | - |
| | Managerial and professional | | | | | 0.1 | (-0.2, 0.4) |
| | Intermediate | | | | | 0.1 | (-0.3, 0.4) |
| | Routine | | | | | 0.1 | (-0.3, 0.4) |
| Income quintile | 1, lowest | | | | | Ref. | - |
| | 2 | | | | | 0.2 | (0.0, 0.3) |
| | 3 | | | | | 0.3 | (0.1, 0.4) |
| | 4 | | | | | 0.4 | (0.3, 0.6) |
| | 5, highest | | | | | 0.6 | (0.4, 0.8) |
| Employment status | Not in paid employment | | | | | Ref. | - |
| | Full-time | | | | | -0.1 | (-0.4, 0.2) |
| | Part-time | | | | | 0.1 | (-0.3, 0.4) |
| Children under 16 | 0 | | | | | Ref. | - |
| | 1 | | | | | 0.1 | (0.0, 0.3) |
| | 2 | | | | | 0.0 | (-0.2, 0.2) |
| | 3 or more | | | | | -0.2 | (-0.5, 0.1) |
| Cohabiting status | Single, separated or widowed | | | | | Ref. | - |
| | Married or cohabiting | | | | | 0.2 | (0.0, 0.3) |

| | | **Model 1** | | **Model 2** | | **Model 3** | |
|---|---|---|---|---|---|---|---|
| | **Fruit and vegetables** | **Coeff.** | **95% CI** | **Coeff.** | **95% CI** | **Coeff.** | **95% CI** |
| Household size | 1 | | | | | Ref. | - |
| | 2 | | | | | 0.0 | (-0.2, 0.2) |
| | 3 to 4 | | | | | -0.1 | (-0.3, 0.2) |
| | 5 or more | | | | | 0.2 | (-0.1, 0.5) |
| GHQ-12 score | per point | | | | | 0.0 | (0.0, 0.0) |
| Self-rated health | Excellent, very good or good | | | | | Ref. | - |
| | Fair or poor | | | | | -0.2 | (-0.3, -0.1) |
| Outcome wave | Wave 7 | | | | | Ref. | - |
| | Wave 9 | | | | | 0.0 | (-0.1, 0.1) |
| | Wave 11 | | | | | 0.2 | (0.1, 0.4) |
| | Wave 13 | | | | | 0.1 | (0.0, 0.2) |

Notes: Coefficients are in portions per day. As for Table S.9.

### S11: Interactions

**Table S.13:** P-values of Wald tests for interactions between latent class of caregiving intensity and sex, and between latent class and age group, for each health behaviour (n=8,556). Interaction terms were added to Model 3 in separate models, and the tests were based on estimates pooled across ten imputed datasets.

| Outcome | Latent class by sex | Latent class by age group |
| --- | --- | --- |
| Physical inactivity | 0.12 | 0.39 |
| Fruit and vegetable consumption | 0.95 | 0.60 |
| Problematic drinking | 0.72 | 0.68 |
| Current smoking | 0.46 | 0.29 |

### S12: Sensitivity analyses

Two sensitivity analyses were carried out for the latent class analysis. First, the state distribution plots of the five-class solution were reproduced with waves without caregiving shown as a separate state (Figure S.9). Second, the latent class analysis was repeated in a larger sample of 10,200 participants that included the 1,644 participants without caregiving intensity observed in at least two consecutive waves (Tables S.14 and S.15). The caregiving intensity sequences of these participants are shown in Figure S.10.

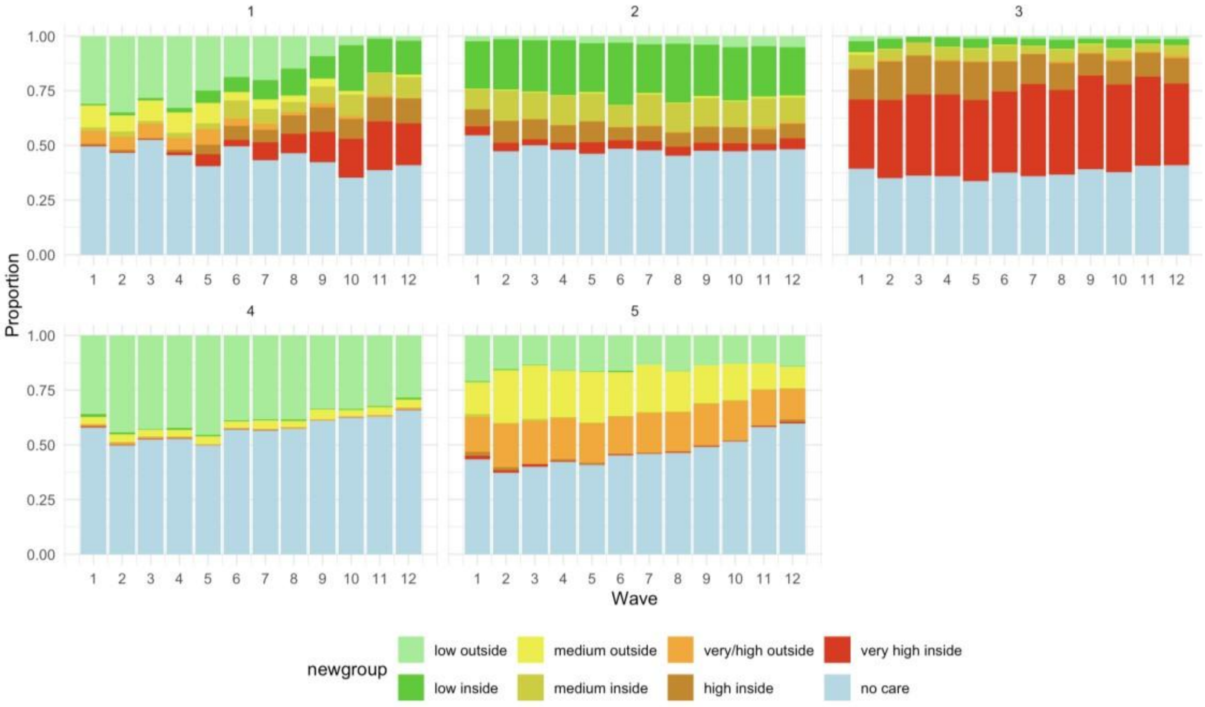



**Figure S.9:** State distribution plots of the five-class solution with waves without caregiving shown as a separate state ("no care"), UKHLS waves 2 to 13 (n=8,556). Panels 1 to 5 show the classes Increase, Low to medium inside, High inside, Low outside and Mixed outside, and waves 1 to 12 on the horizontal axis correspond to UKHLS waves 2 to 13.

**Table S.14:** Fit statistics of latent class models of caregiving intensity including participants without two consecutive waves of caregiving intensity observed (n=10,200).

| Classes | Log-likelihood | Residual df | BIC | aBIC | cAIC | Likelihood ratio | Entropy |
|---|---|---|---|---|---|---|---|
| 1 | -78,436.62 | 10,128 | 157,537.8 | 157,309.0 | 157,609.8 | 8,760.333 | |
| 2 | -62,653.29 | 10,055 | 126,644.9 | 126,184.2 | 126,789.9 | 5,690.644 | 0.933 |
| 3 | -60,096.33 | 9,982 | 122,204.8 | 121,512.1 | 122,422.8 | 5,255.981 | 0.847 |
| 4 | -57,808.92 | 9,909 | 118,303.8 | 117,379.1 | 118,594.8 | 4,648.193 | 0.824 |
| 5 | -57,190.35 | 9,836 | 117,740.5 | 116,583.7 | 118,104.5 | 4,532.706 | 0.783 |
| 6 | -56,691.58 | 9,763 | 117,416.7 | 116,028.0 | 117,853.7 | 4,445.011 | 0.719 |
| 7 | -56,188.45 | 9,690 | 117,084.3 | 115,463.6 | 117,594.3 | 4,290.017 | 0.711 |
| 8 | -55,775.39 | 9,617 | 116,932.0 | 115,079.3 | 117,515.0 | 4,219.763 | 0.734 |

Notes: Abbreviations as in Table S.6. Entropy for the five-class solution was 0.78, compared with 0.81 in the main analysis.

**Table S.15:** Matrix of average posterior probabilities of class membership for the five-class solution including participants without two consecutive waves of caregiving intensity observed (n=10,200).

| Assigned class | 1 | 2 | 3 | 4 | 5 |
|---|---|---|---|---|---|
| 1 | **0.77** | 0.08 | 0.04 | 0.08 | 0.03 |
| 2 | 0.05 | **0.87** | 0.06 | 0.01 | 0.00 |
| 3 | 0.02 | 0.07 | **0.90** | 0.00 | 0.00 |
| 4 | 0.04 | 0.01 | 0.00 | **0.91** | 0.04 |
| 5 | 0.05 | 0.00 | 0.00 | 0.10 | **0.85** |

Notes: Classes are numbered as estimated in this model and do not necessarily correspond to the classes of the main analysis.

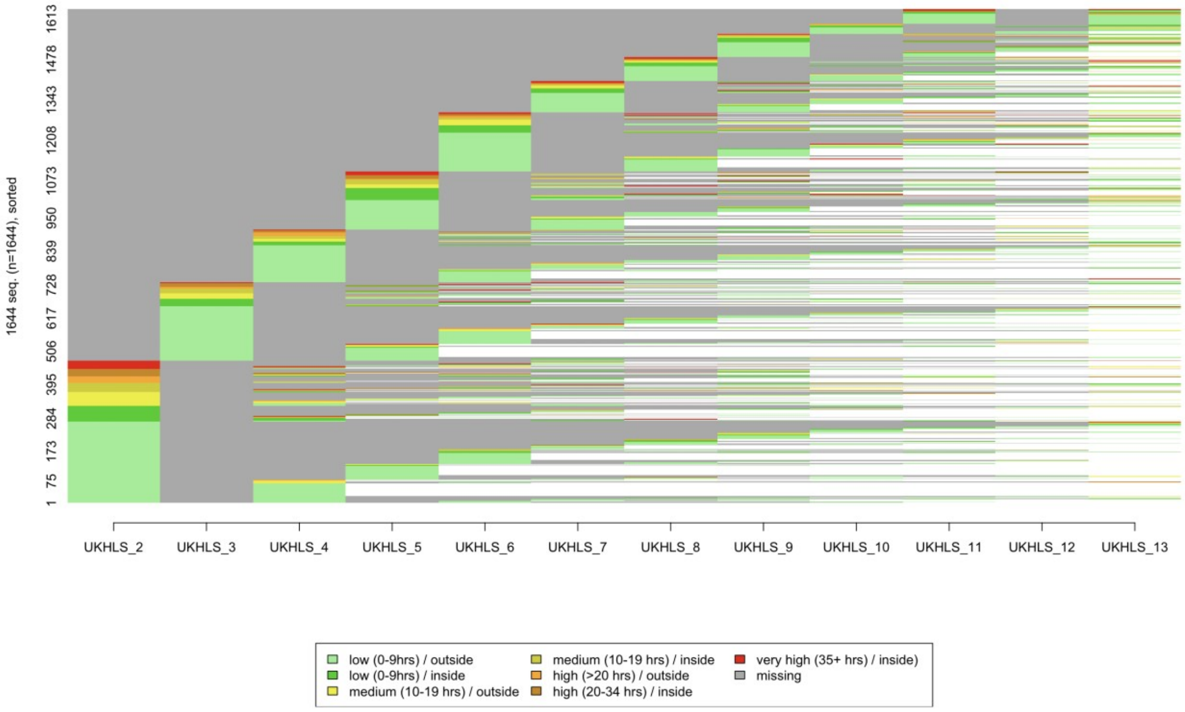


**Figure S.10:** Sequence index plot of caregiving intensity across UKHLS waves 2 to 13 for participants excluded because caregiving intensity was not observed in at least two consecutive waves (n=1,644).

### S13: UKHLS content plan

**Table S.16:** UKHLS long term plan, adapted from University of Essex

| **Module** | **Waves** | | | | | | | | | | | | |
|---|---|---|---|---|---|---|---|---|---|---|---|---|---|
| | **1** | **2** | **3** | **4** | **5** | **6** | **7** | **8** | **9** | **10** | **11** | **12** | **13** |
| Diet | | x | | | x | | x | | x | | x | | x |
| Physical activity | | x | | | x | | x | | x | | x | (x) | x |
| Smoking | | x | | | x | x | x | x | x | x | x | x | x |
| Alcohol consumption | | x | | | x | | x | | x | | x | (x) | x |
| Caregiving | x | x | x | x | x | x | x | x | x | x | x | x | x |

(x) added mid-field in response to the COVID-19 pandemic.
